# KERAFound: Foundation Models for Anterior Segment Ocular Imaging

**DOI:** 10.64898/2026.12.17.26370780

**Authors:** Shafi Balal, Andrew W Kam, Lynn Kandakji, Sophia Reifeltshammer, Nino D Hirnschall, Kuang Hu, Benjamin Yixing Xu, Jayanth Kumar Mallapu, Ameenat L Solebo, Colin J Chu, Andrea Servillo, Federica Mustoni, Maria Chiara Rivolta, Takahiro Ninomiya, Alessandro Rabiolo, Robert Herber, Sundas Maqsood, Scott Hau, Marcello Leucci, Hossam Ziada, Ahmed El-Massry, Damien Gatinel, Oliver Findl, Stefan Georgiev, Daniel M Gore, Nikolas Pontikos, Pearse A Keane, Yukun Zhou, Bruce D Allan

## Abstract

**OBJECTIVE:** To determine whether additional domain-specific self-supervised pretraining on anterior segment images improves foundation model performance in downstream deep learning on anterior segment images.

**DESIGN:** Retrospective development and evaluation study.

**SUBJECTS:** Pretraining was undertaken on 1,243,211 anterior segment optical coherence tomography (AS-OCT) B-scans and 720,597 Placido topography images from five units across four countries. Downstream training was on a range of AS-OCT and Placido image datasets, drawn predominantly from Moorfields Eye Hospital, London.

**METHODS:** We continued self-supervised pretraining of vision transformers, DINOv3 (initialised from natural-image weights) and a masked autoencoder (MAE; from ImageNet weights), on AS-OCT B-scans and Placido topography images. Each anterior segment model (KERAFound) and its generic starting model were fine-tuned identically and compared for keratoconus diagnosis and progression prediction, angle closure diagnosis, differentiation of bacterial from Acanthamoeba keratitis, and for detection of diabetes, hypertension and dyslipidaemia. Keratoconus diagnosis models were also tested on an external dataset from a different AS-OCT device.

**MAIN OUTCOME MEASURES:** Area under the receiver-operating-characteristic curve (AUROC) and the proportion of labelled training data needed to match full-data performance.

**RESULTS:** Across nine AS-OCT and Placido task-input combinations, mean AUROC was 0.82 for KERAFound-DINOv3, 0.80 for KERAFound-MAE, 0.78 for ImageNet MAE and 0.77 for generic DINOv3. KERAFound-DINOv3 ranked first in seven of nine combinations (P=0.004 versus generic models). With 10% to 20% of training labels, KERAFound-DINOv3 matched or exceeded the full-data AUROC of generic DINOv3 for several tasks. Subgroup performance gaps by sex, ethnicity and age were similar across encoders.

**CONCLUSIONS:** KERAFound domain-specific anterior segment pretrained foundation models outperformed generic starting models across a range of downstream tasks in ocular and systemic disease. The KERAFound model suite is available publicly and can help to alleviate the annotation burden of experts to enable broad clinical AI applications from anterior segment imaging.

**Précis:** Self-supervised pretraining of two foundation models on almost two million AS-OCT and Placido images improved performance and label efficiency over generic foundation models in most anterior segment and systemic disease tasks, with the largest gains for keratoconus progression prediction.

## Introduction

Foundation models are large neural networks pretrained, often by self-supervised learning (SSL), on broad unlabelled data. Due to the breadth and size of their pretraining datasets, foundation models tend to generalise better and require smaller labelled datasets for equivalent or superior performance in downstream supervised learning tasks.^1–3^ Vision foundation models are initially trained on large natural image datasets. Additional ‘domain-specific’ pretraining on images drawn from the same class, or domain, as those used in downstream supervised deep learning tasks may further enhance model performance. In ophthalmology, RETFound demonstrated the advantage of additional, domain-specific SSL for downstream deep learning based on retinal imaging. RETFound was pretrained with masked autoencoding (MAE) on 1.6 million unlabelled fundus photographs and optical coherence tomography (OCT) scans. It outperformed ImageNet-initialised models across a range of ocular and systemic disease classification and prediction tasks based on retinal images, with the term ‘oculomics’ coined to describe a new field of predicting systemic health states from ocular images.^4,5^ Since then, self-distillation methods such as DINOv2 and DINOv3 have produced natural-image encoders trained on over a billion images,^6,7^ and recent retinal work suggests that these newer foundation models are reducing the added value of additional domain-specific pretraining.^8^ The extent to which domain-specific pretraining remains worthwhile for newer foundation models is therefore an open question.^8,9^

The application of foundation models to downstream supervised learning using anterior segment imaging has received less attention. Anterior segment OCT (AS-OCT) and Placido-disc topography are the standard investigations for corneal shape and thickness.^10^ Routine applications include diagnosing keratoconus and monitoring for disease progression,^11,12^ assessing microbial keratitis,^13^ and assessing the drainage angle.^14^ Deep learning models for classification and prediction tasks in anterior segment disease have previously been trained one task at a time on small, labelled datasets. Foundation models have not been trained at scale on AS-OCT or Placido images,^15^ and the search for signals marking systemic disease risk similar to those observed in external eye and retinal images is at an early stage.^16–18^

Here we present KERAFound, a set of anterior segment foundation models pretrained on almost two million real unlabelled AS-OCT and Placido images. Using the RETFound evaluation protocol to allow direct comparison,^4^ we adapted these models to a range of downstream clinical tasks with identical fine-tuning and asked four questions. First, does continued domain-specific pretraining on anterior segment images improve downstream performance and label efficiency compared with the generic starting models? Second, do performance gains vary between starting foundation models? Third, do performance gains generalise across sites and devices? Fourth, can AS-OCT detect diabetes, hypertension and dyslipidaemia, and does domain pretraining strengthen this signal?

## Methods

### Study design and data sources

This was a retrospective development and evaluation study (Fig. 1) reported according to the TRIPOD+AI framework (Table S1).^19^ Pretraining and downstream training data was collected in the course of routine clinical care at Moorfields Eye Hospital, London, United Kingdom, and safely deidentified for research use within the INSIGHT Moorfields Cornea Anterior Segment Dataset (CADMUS).^20^ Additional unlabelled pretraining images, anonymised at source, came from the Vienna Institute for Research in Ocular Surgery, Vienna, Austria; the Rothschild Foundation Hospital, Paris, France; El Ziada eye centre, Cairo, Egypt; and El-Massry eye centre, Alexandria, Egypt. External evaluation was on deidentified data from the Department of Ophthalmology, University Hospital Carl Gustav Carus, TU Dresden, Germany. Angle closure data came from the Glaucoma Service of the Azienda Ospedaliero-Universitaria (AOU) Maggiore della Carità, Novara, Italy. This was observational research on deidentified data collected in the course of routine clinical care analysed in a secure research environment with no special requirements for individual consent or institutional review board approval.^21,22^ We accessed the datasets using the INSIGHT^23^ virtual research environment (HRA ref: 20/WS/0087). This study complies with the Declaration of Helsinki.

**Figure 1.**
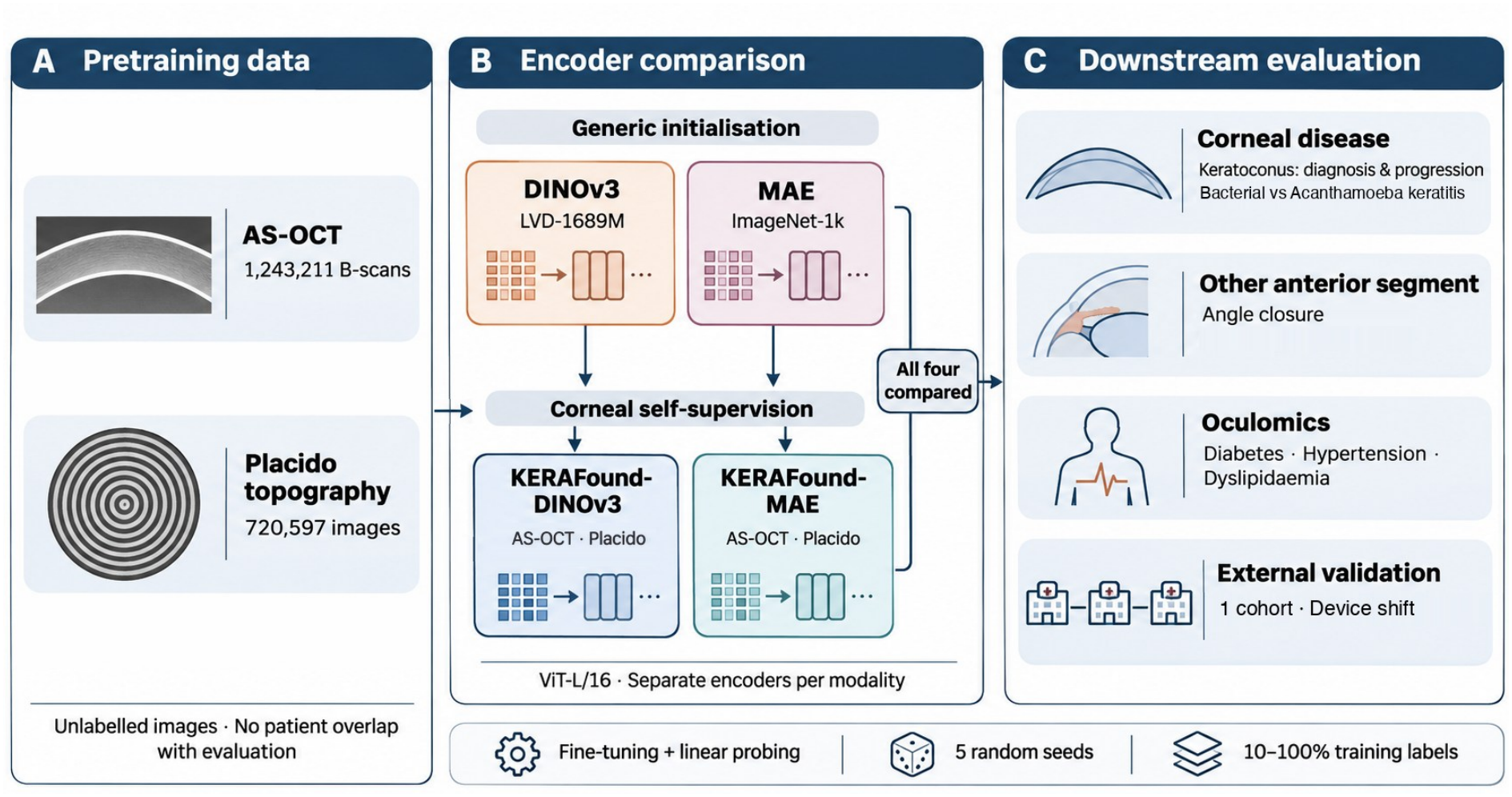
Study Design. Panel A shows the unlabelled images used for self-supervised pretraining; no labels, metadata or downstream eyes were included. Panel B shows the four encoders compared (all ViT-Large/16). KERAFound-DINOv3 continued DINOv3 pretraining from the LVD-1689M weights with the official DINOv3 code; KERAFound-MAE continued masked-autoencoder pretraining from ImageNet weights. Panel C shows the downstream tasks and external evaluations. All encoders were adapted with identical fine-tuning (linear probing is reported in the Supplementary Appendix), with five random seeds and training-label fractions of 10% to 100%. AS-OCT denotes anterior segment optical coherence tomography.

### Pretraining data

The pretraining corpus contained 1,243,211 AS-OCT and Scheimpflug B-scans and 720,597 Placido topography images, with no labels, clinical metadata or demographic information. Of these, approximately 72% came from Moorfields Eye Hospital (CADMUS), 13% from Vienna, 11% from Paris and 4% from Cairo and Alexandria. Images were acquired with five devices: MS-39, Sirius, and Peramis (all manufactured by CSO Italia, Florence, Italy), Atlas and Cirrus (both manufactured by Carl Zeiss Meditec AG, Jena, Germany).

Scheimpflug imaging was used alongside OCT images to augment generalisability for the AS-OCT foundation model, but downstream training was exclusively on AS-OCT and Placido images. Datasets used in downstream supervised learning were isolated from pretraining data, with no crossover of images or patients between datasets. AS-OCT images were exported as 8-bit greyscale, replicated to three channels, resized to 224 × 224 pixels and normalised with ImageNet statistics.

### KERAFound models

All models used ViT-Large architecture with 16 × 16-pixel patches (about 300 million parameters).^24^ We initialised KERAFound-DINOv3 from DINOv3 ViT-L/16 weights distilled from the LVD-1689M natural-image dataset^7^ and further pretrained it on anterior segment images with the official DINOv3 code (commit 6876159), following the RETFound-DINOv2 approach.^8^ We trained separate models for AS-OCT and Placido images for 100 epochs; the teacher network was used for all downstream work. KERAFound-MAE was initialised from ImageNet-1k MAE weights^5,25^ and pretrained for 800 epochs on the same AS-OCT and Placido images with the RETFound code (https://github.com/rmaphoh/RETFound) and methodology.^4^ Pretraining hyperparameters and hardware are listed in Table S2. The four encoders therefore form a two-by-two comparison of SSL methods (DINOv3 versus MAE) and pretraining domains (generic natural images versus anterior segment images).

### Downstream tasks

We defined seven binary classification tasks: keratoconus diagnosis and keratoconus progression prediction from the baseline scan (AS-OCT and Placido images), differentiation of bacterial from Acanthamoeba keratitis (AS-OCT), angle closure status (ANTERION AS-OCT angle crops) and detection of diabetes, hypertension and dyslipidaemia (AS-OCT). Table 1 summarises the cohorts, and Table S3 gives full inclusion criteria and label definitions for every task. Keratoconus progression was defined as previously published.^26,27^

**Table 1.** Downstream tasks and cohorts.

| **Task** | **Clinical question** | **Data source; device; input** | **Cases** | **Controls** | **Training eyes (positive)** | **Validation eyes (positive)** | **Test eyes (positive)** | **Patients** | **Age, mean (SD), yr** |
|---|---|---|---|---|---|---|---|---|---|
| Keratoconus diagnosis | Is this keratoconus? | MEH; MS-39; AS-OCT, Placido | Coded keratoconus | Age-matched normal eyes | 1,463 (1,101) | 399 (297) | 775 (583) | 1,348 | 28.4 (9.5) |
| Keratoconus progression | Will this eye progress? | MEH; MS-39; AS-OCT, Placido (baseline) | Progression on repeated tomography | Stable ≥24 months | 883 (279) | 243 (76) | 496 (164) | 1,104 | 27.3 (7.6) |
| Bacterial vs. Acanthamoeba keratitis | Acanthamoeba vs. bacterial keratitis | MEH; MS-39; AS-OCT | PCR or culture-positive Acanthamoeba keratitis | PCR or culture-positive bacterial keratitis | 5-fold cross-validation | – | 291 (130), pooled | 280 | 47.1 (19.4) |
| Angle closure (AOU) | Closed vs. open angle | AOU; ANTERION; AS-OCT angle crops | ITC ≥180° and/or PAS | Open angles | 246 (44) | 68 (11) | 140 (26) | 256 | 69.6 (12.8) |
| Diabetes | Does AS-OCT carry a diabetes signal? | MEH; MS-39; AS-OCT | Recorded diagnosis | Matched controls | 2,498 (1,258) | 611 (308) | 1,396 (704) | 2,332 | 66.2 (13.4) |
| Hypertension | Does AS-OCT carry a hypertension signal? | MEH; MS-39; AS-OCT | Recorded diagnosis | Matched controls | 2,437 (1,215) | 634 (317) | 1,450 (724) | 2,338 | 69.5 (11.8) |
| Dyslipidaemia | Does AS-OCT carry a dyslipidaemia signal? | MEH; MS-39; AS-OCT | Recorded diagnosis | Matched controls | 833 (417) | 165 (83) | 474 (232) | 766 | 69.4 (10.8) |

Counts are eyes, with the number of positive eyes in parentheses; training, validation and test sets were split 55/15/30 by patient (Methods). Keratoconus diagnosis and keratoconus progression prediction cohorts used both AS-OCT and Placido images; counts shown are for AS-OCT (Placido counts are in Table S3). The oculomics cohorts (diabetes, hypertension and dyslipidaemia) share one patient-level split, and each case was matched to a control on age. Age is weighted across classes. The external validation dataset is described in Table S3. AOU Azienda Ospedaliero-Universitaria Maggiore della Carità, Novara, Italy; ITC iridotrabecular contact; PAS peripheral anterior synechiae; MEH Moorfields Eye Hospital, London, United Kingdom

We split each task at patient level into training (55%), validation (15%) and test (30%) sets, keeping both eyes and all visits of a patient together. Nested subsets containing 10%, 20%, 40%, 60%, 80% and 100% of training patients were drawn for each of five random seeds. The unit of analysis was the eye; because each eye contributed several B-scans or images, its predicted probability was the mean of the model’s predictions across them.

### Adaptation

We adapted every encoder in the same way. For fine-tuning we followed the RETFound method:^4^ global average pooling of final-layer patch tokens, layer normalisation and a linear head, trained end to end with AdamW^28^ (learning rate 5×10⁻⁴, layer-wise decay 0.65, weight decay 0.05), drop path 0.2, label smoothing 0.1, batch size 64, 30 epochs with warm-up and cosine decay, and standard augmentation. The checkpoint with the highest validation area under the receiver-operating-characteristic curve (AUROC) was evaluated once on the test set. Each configuration was trained five times with different random seeds; the five models’ predicted probabilities were averaged for each eye (the five-seed ensemble), and this ensemble was used for all reported estimates. The spread of AUROC across seeds is given in the Supplementary Appendix as a measure of training variability.

### External evaluation

We applied models without further training to an external dataset (Table S3). To test transfer of keratoconus models across AS-OCT devices, we developed models on ANTERION scans from TU Dresden, Germany and applied them to all of the Moorfields MS-39 keratoconus cohort (Methods S4).

### Statistical analysis

Model power was compared using the AUROC, or binary classification power independent of the output probability discrimination threshold, where 0.5 is chance and 1.0 is perfect. We trained each model five times (seeds) and averaged the results (ensemble), then tested each model on patients from our own institutions who were not used for training. To show the range of uncertainty, we resampled patients 2,000 times (bootstrapping), keeping each patient’s multiple records together. Three comparisons were prespecified for each task and input: KERAFound-DINOv3 versus generic DINOv3 and KERAFound-MAE versus ImageNet MAE, to examine the effect of domain-specific pretraining for each self-supervised method, and KERAFound-DINOv3 versus KERAFound-MAE. Paired differences in AUROC were estimated on the same bootstrap resamples and tested with Holm correction within each task and input.^29^ Across tasks, encoders were compared with two-sided Wilcoxon signed-rank tests on the nine AS-OCT and Placido task–input combinations. The primary outcome (AUROC difference between models) is reported with 95% confidence intervals and P values. Secondary outcomes (external validation, label efficiency, the area under the precision–recall curve, sensitivity and specificity at the Youden threshold chosen on the validation set,^30^ Brier score and expected calibration error), subgroup analyses and exploratory analyses are reported with 95% confidence intervals only. Analyses used Python 3.11 and PyTorch 2.4.1 on NVIDIA A100 graphics processing units.

## Results

### Study cohorts

Datasets used in downstream model training are summarised in Table 1.

### Overall performance

Anterior segment pretraining improved both starting models. With fine-tuning, KERAFound-DINOv3 had the highest AUROC in 7 of the 9 AS-OCT and Placido task/input combinations (Fig. 2). Mean AUROC across these nine combinations was 0.82 for KERAFound-DINOv3, 0.80 for KERAFound-MAE, 0.78 for ImageNet MAE and 0.77 for generic DINOv3 (P=0.004 for KERAFound-DINOv3 versus generic DINOv3 and P=0.02 for KERAFound-MAE versus ImageNet MAE). Full metrics, including calibration, are given in Tables S4 to S7.

**Figure 2.**
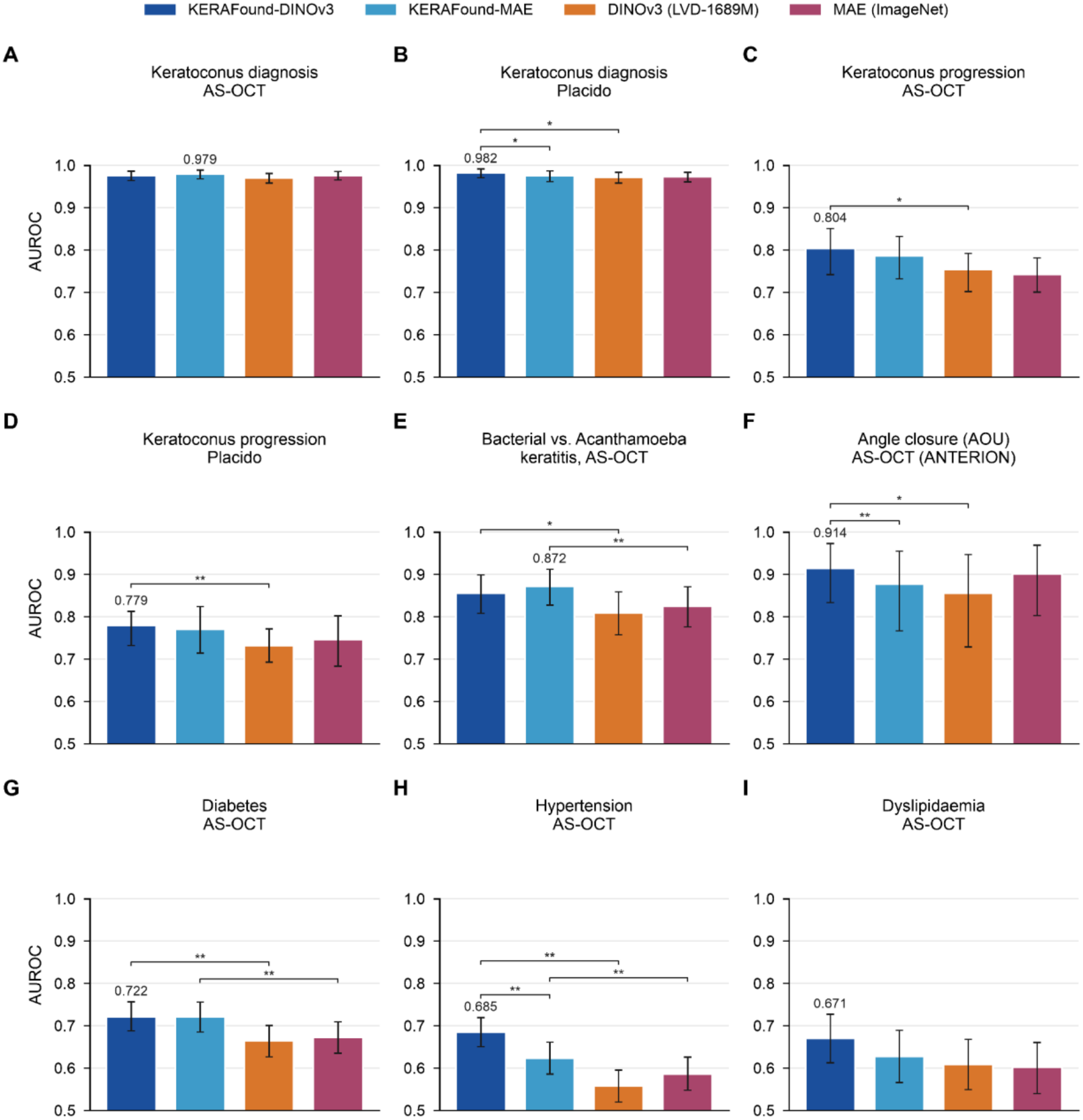
Internal Test Performance after Fine-Tuning. Panels A through I show the area under the receiver-operating-characteristic curve (AUROC) of the five-seed ensemble for each binary task and input on the internal test set. Error bars are 95% confidence intervals from 2,000 patient-level bootstrap resamples, and the value of the best encoder is printed above its bar. Brackets mark the prespecified comparisons (KERAFound-DINOv3 versus KERAFound-MAE, KERAFound-MAE versus ImageNet MAE and KERAFound-DINOv3 versus generic DINOv3) that were significant after Holm adjustment: * P<0.05, ** P<0.01, *** P<0.001; unmarked comparisons were not significant. All panels share the same y-axis scale (0.5 to 1.0).

### Corneal disease

With AS-OCT, keratoconus diagnosis AUROCs did not differ significantly between encoders. With Placido images, KERAFound-DINOv3 reached 0.982, higher than generic DINOv3 (0.972; difference, 0.010; 95% CI, 0.003 to 0.018; adjusted P=0.03).

The largest gain was in keratoconus progression prediction from the baseline scan: KERAFound-DINOv3 reached 0.804 with AS-OCT and 0.779 with Placido images, compared with 0.754 and 0.732 for generic DINOv3 (Fig. 2C and 2D).

For differentiating bacterial from Acanthamoeba keratitis on AS-OCT (291 eyes, 130 with Acanthamoeba keratitis; pooled cross-validation), KERAFound-MAE reached an AUROC of 0.872 and KERAFound-DINOv3 0.855, compared with 0.824 for ImageNet MAE (difference, 0.048; 95% CI, 0.017 to 0.079; P=0.002) and 0.810 for generic DINOv3 (difference, 0.046; 95% CI, 0.003 to 0.086; P=0.04).

### Angle closure status

For *angle closure status* on ANTERION images (AOU), KERAFound-DINOv3 reached 0.914, compared with 0.856 for generic DINOv3 (adjusted P=0.04).

### Oculomics

Systemic disease was detected from AS-OCT with moderate accuracy, with the largest relative gains from anterior segment pretraining. For *hypertension detection*, KERAFound-DINOv3 had an AUROC of 0.685, compared with 0.558 for generic DINOv3 (difference, 0.127; 95% CI, 0.087 to 0.170; adjusted P=0.002). For *diabetes detection*, KERAFound-DINOv3 had an AUROC of 0.722, compared with 0.665 (adjusted P=0.002) for generic DINOv3. For *dyslipidaemia detection*, KERAFound-DINOv3 had an AUROC of 0.671 compared with 0.609 for generic DINOv3 (adjusted P=0.11).

### External evaluation

KERAFound models transferred well across devices (Fig. 3). Keratoconus diagnosis models developed on Dresden ANTERION scans and applied to Moorfields MS-39 scans reached 0.935 with KERAFound-DINOv3 compared with 0.750 for generic DINOv3 (difference, 0.185; 95% CI, 0.159 to 0.212). Results on the ANTERION internal test set are given in Table S8.

**Figure 3.**
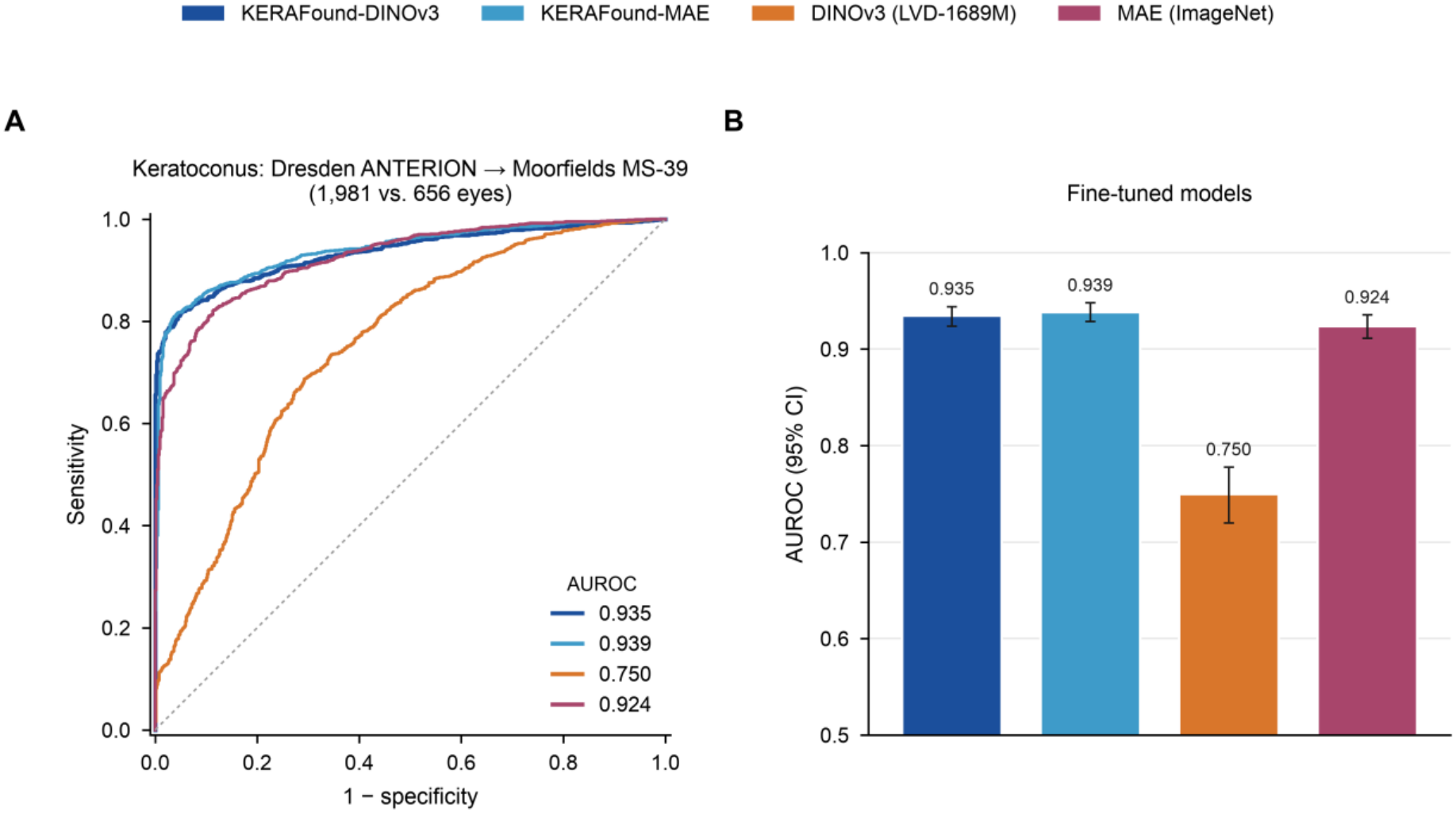
External Evaluation. Panel A shows receiver-operating-characteristic curves for fine-tuned keratoconus models developed on ANTERION scans from TU Dresden and applied without further training to all 2,637 Moorfields MS-39 eyes. Area under the receiver-operating-characteristic curve (AUROC) values in the legend are listed in the same encoder order as the key. Panel B shows the AUROCs of the same fine-tuned models with 95% confidence intervals; as a secondary outcome, external results are shown with confidence intervals only.

### Label efficiency

KERAFound-DINOv3 needed less labelled data than the generic encoders for most tasks (Fig. 4). For bacterial versus Acanthamoeba keratitis, it reached an AUROC of 0.810 with 20% of training labels, more than generic DINOv3 achieved with 100% of labels (0.801). For *keratoconus diagnosis* on Placido images, it reached 0.973 with 10% of labels, against 0.972 for generic DINOv3 with 100% of labels. For *hypertension detection* on AS-OCT, it exceeded the full-data performance of both generic encoders with just 20% of labels.

**Figure 4.**
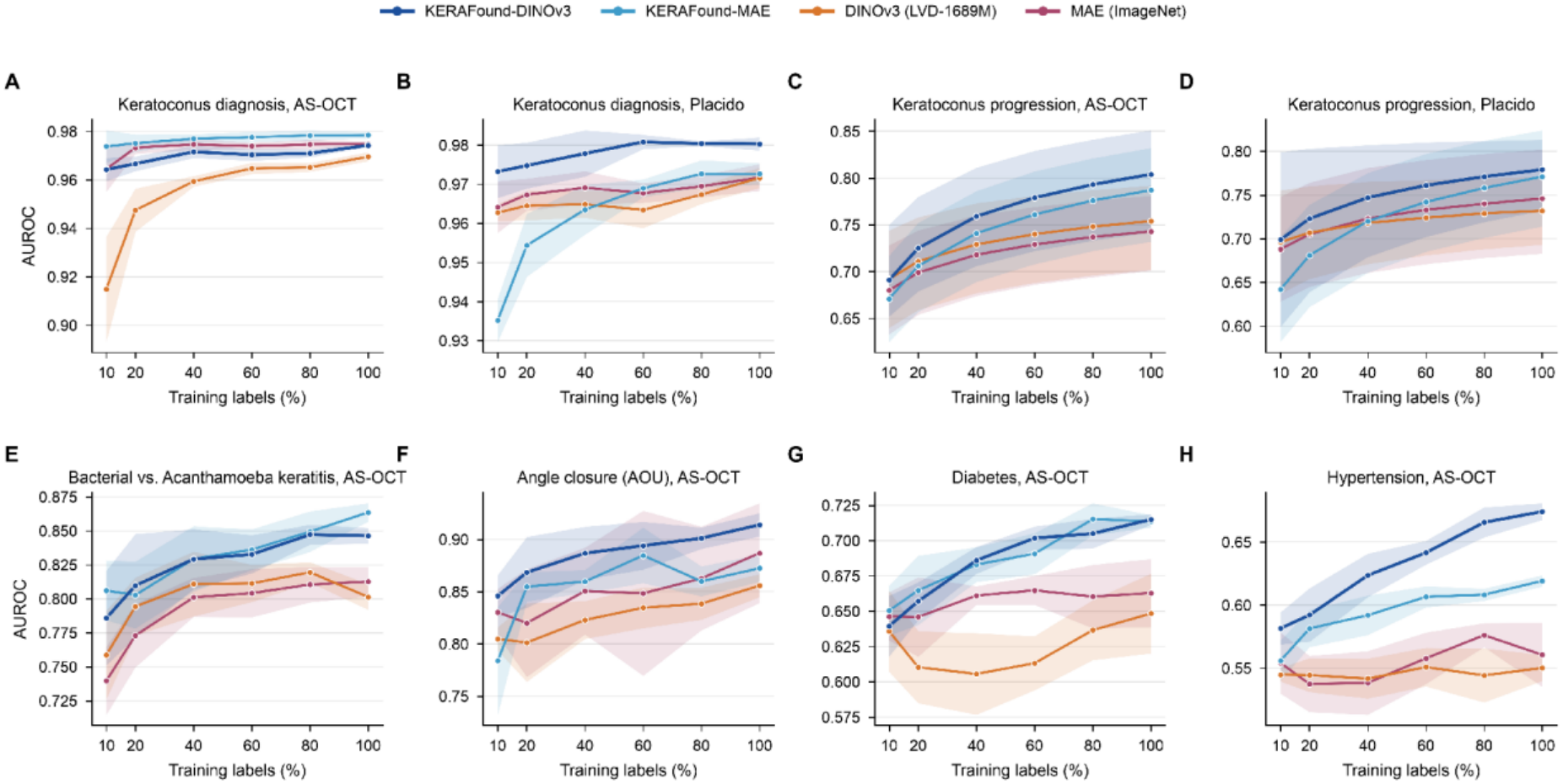
Label Efficiency. Each panel shows test area under the receiver-operating-characteristic curve as a function of the percentage of training labels used for fine-tuning, for selected tasks; lines show the mean of five seeds and shaded bands ±1 SD.

## Discussion

We developed KERAFound, a set of foundation models for AS-OCT and Placido topography, and compared them with their generic starting models under identical adaptation. Continued pretraining on anterior segment images improved performance for most AS-OCT and Placido tasks, and the DINOv3 version performed best. The largest gains were in harder tasks, such as keratoconus progression prediction from a single baseline scan, bacterial versus Acanthamoeba keratitis detection, detecting systemic disease from AS-OCT, and in transfer to a new device. Gains were small where all encoders were near the ceiling, such as keratoconus diagnosis, although even there, KERAFound-DINOv3 needed less labelled data.

These findings extend the RETFound paradigm^4^ to the anterior segment and bear on whether domain-specific pretraining is still useful now that natural-image models are trained on over a billion images.^7,8^ We found domain-specific pretraining to remain helpful in improving model performance. We also found that generic DINOv3, despite being trained on over a thousand times more images than ImageNet MAE, was not consistently better than ImageNet MAE in our tasks. The two-by-two design suggests that the pretraining domain mattered more than the SSL method when encoders were fine-tuned. With frozen features, the two KERAFound models were similar, whereas with fine-tuning KERAFound-DINOv3 was better in 7 of 9 combinations. This is similar to recent results for retinal image tasks, in which DINOv2-based specialist models were best for ocular disease.^8^

Keratoconus progression prediction is clinically important because cross-linking is most effective before vision is lost,^31,32^ and current practice relies on repeated tomography over months. Our baseline-scan model reached an AUROC of 0.80, which suggests that a single baseline image contains prognostic information. This was slightly higher than earlier task-specific models using Placido (0.76) and AS-OCT (0.77) alone, but lower than models combining both modalities with tabular clinical data (0.84).^27^ Discrimination at this level supports triage rather than individual treatment decisions, as proposed in our multimodal referral pathway.^27^

Deep learning detects diabetes from retinal photographs with AUROCs of 0.73 to 0.92^33,34^ and hypertension with 0.65 to 0.85.^35,36^ Whether images add to clinical risk factors is unclear: for type 2 diabetes, fundus images outperformed clinical metadata in one multicohort study (external AUROC, 0.85 versus 0.80)^34^ but not traditional risk factors in a study on UK Biobank data (internal AUROC, 0.73 versus 0.81).^33^ That the anterior segment carries systemic signals is not unexpected: corneal arcus has long been associated with dyslipidaemia, and deep learning detects diabetes and other systemic conditions from external eye photographs.^18^ Our results suggest that AS-OCT also carries signals for diabetes and hypertension. AUROCs of 0.69 to 0.72, however, are low for screening, and in this study, reflected the presence of a recorded diagnosis (yes or no) rather than disease severity or control. Whether AS-OCT, or retinal imaging, adds to widely available external eye photographs and questionnaire data will need to be tested in multimodal models. Because controls were not matched for ethnicity, and disease prevalence differed by ethnicity, part of this signal may reflect ethnicity-related anatomy, such as iris appearance; the lower within-ethnicity AUROCs are the fairer estimate, and future datasets should match or adjust for ethnicity. Anterior segment pretraining did not widen or narrow subgroup differences.

The external evaluation results suggest that anterior segment pretraining may make models more robust to a change of device. KERAFound-DINOv3 generalised from ANTERION to MS-39 scans for keratoconus diagnosis, whereas generic DINOv3 lost much of its accuracy on MS-39 scans despite near-perfect internal performance.

Supplementary analyses supported these findings. With frozen features (linear probing), both KERAFound models outperformed their generic starting models in most task–input combinations, and KERAFound-DINOv3 again transferred best from ANTERION to MS-39 scans (Supplementary Appendix, Results S1). Subgroup performance gaps by sex, ethnicity and age were similar for KERAFound and generic encoders (Results S2). Grad-CAM maps of KERAFound-DINOv3 concentrated on the central cornea on AS-OCT and on the inferior Placido rings, whereas those of generic DINOv3 were more diffuse (Results S3); such maps are qualitative and do not show that a model relies on clinically meaningful features.

This study has limitations. First, most of the data used in downstream deep learning tasks came from a single centre (Moorfields Eye Hospital)^37^; the keratitis cohort was small, and the ANTERION keratoconus models were developed on only 271 training eyes. This reflects a general limitation for anterior segment AI research and the relative scarcity of high-quality, labelled anterior segment image datasets.^38^ Second, oculomics labels depended on diagnoses recorded at eye clinic visits, so some controls will have had unrecorded disease. Third, ethnicity was missing for a third or more of test eyes, and demographics could not be linked for the external dataset, so the fairness analysis was limited. Finally, this was a retrospective evaluation, and prospective studies are needed before any new models can be translated to clinical use.

In conclusion, additional domain-specific pretraining on anterior segment images improved foundation model performance and label efficiency in most of the downstream classification tasks on labelled anterior segment images that we examined. Gains were largest for: keratoconus progression prediction; oculomics; and transfer from ANTERION to MS-39 keratoconus scans. The KERAFound suite of models is publicly available. The application of foundation models, including those described here, may help to enable broad clinical AI applications from anterior segment imaging by increasing model power, reducing the size of labelled datasets required for model training, and enhancing generalisability; but further work is required to establish these advantages in different clinical use cases and translate the new generation of AI models to clinical use.

## Data and Code Sharing

CADMUS data are available to approved researchers through the INSIGHT Health Data Research Hub data-access process. KERAFound model weights and code, with instructions for linear probing and fine-tuning, are available at https://github.com/R2Squared/KERAFound.

