## Appendix for "KERAFound: Foundation Models for Anterior Segment Ocular Imaging"

*This appendix has been provided by the authors to give readers additional information about this work.*

### Contents



| | |
|---|---|
| Methods S1. Pretraining | 2 |
| Methods S2. Downstream cohorts and labels | 2 |
| Methods S3. Pre-processing, fine-tuning and linear probing | 2 |
| Methods S4. Keratoconus models developed on ANTERION scans | 3 |
| Methods S5. Statistical analysis | 3 |
| Methods S6. Fairness analysis | 3 |
| Methods S7. Saliency maps | 4 |
| Results S1. Linear probing | 4 |
| Results S2. Fairness | 5 |
| Results S3. Explainability | 5 |
| Table S1. TRIPOD+AI Checklist | 6 |
| Table S2. Pretraining Configuration | 8 |
| Table S3. Downstream Task Definitions | 8 |
| Table S4. Internal Test Performance, Fine-Tuning (100% of Training Labels) | 9 |
| Table S5. Internal Test Performance, Linear Probing (100% of Training Labels) | 11 |
| Table S6. External Evaluation | 12 |
| Table S7. Prespecified Paired Comparisons of AUROC | 13 |
| Table S8. Keratoconus Models Developed on ANTERION Scans | 15 |
| Table S9. Test-Set Demographics and Fine-Tuned Subgroup AUROC Gaps for KERAFound-DINOv3 | 16 |
| Figure S1. Internal Test Performance with Fine-Tuning and Linear Probing | 17 |
| Figure S2. Grad-CAM Saliency Maps | 18 |
| Figure S3. Subgroup Performance Gaps by Sex, Ethnicity and Age | 19 |
| References | 20 |

#### Methods S1. Pretraining

KERAFound-DINOv3 models were initialised from the DINOv3 ViT-L/16 checkpoint distilled from LVD-1689M (dinov3_vitl16_pretrain_lvd1689m) and trained with the unmodified DINOv3 code (github.com/facebookresearch/dinov3, commit 6876159), following the continued-pretraining approach used for RETFound-DINOv2.[1] KERAFound-MAE models were initialised from the ImageNet-1k MAE ViT-L/16 checkpoint (mae_pretrain_vit_large) and trained with the RETFound code (github.com/rmaphoh/RETFound) following the RETFound method.[2,3] Checkpoints were loaded strictly for downstream work (no missing or unexpected encoder keys); for DINOv3 the teacher backbone was used and the DINO and iBOT heads were discarded, and for MAE the decoder was discarded. Configuration details are in Table S2.

#### Methods S2. Downstream cohorts and labels

Moorfields data were linked by pseudonymous patient key across tomography exports, coded diagnoses, appointments, operations and images. MS-39 AS-OCT acquisitions with the R12_2_16, R12_5_10 and R25_1_16 protocols were used. Cohort inclusion criteria and label definitions for every task are given in Table S3.

#### Methods S3. Pre-processing, fine-tuning and linear probing

Whole images were resized to 224 × 224 pixels (bicubic), replicated to three channels and normalised with ImageNet statistics. ANTERION DICOM images were rescaled to 8 bits between the 0.5th and 99.5th intensity percentiles. For angle closure, each B-scan gave two square crops over the iridocorneal angles (the right crop mirrored), and probabilities were averaged over both angles and all B-scans of a unit. All encoders used the same head: global average pooling of the final-layer patch tokens (excluding class and register tokens), layer normalisation and a linear classifier. Fine-tuning used AdamW (learning rate $5 \times 10^{-4}$, layer-wise decay 0.65, weight decay 0.05), drop path 0.2, label smoothing 0.1, batch size 64, bfloat16 precision, 30 epochs (at least 600 steps) with 10% linear warm-up and cosine decay, random resized cropping (scale 0.6 to 1), horizontal flipping and brightness and contrast jitter, and early stopping on validation area under the receiver operating characteristic curve (AUROC) (patience 10). Linear probing fitted L2-regularised logistic regression on standardised features (penalty chosen from $10^{-6}$ to 10 on validation AUROC) in double precision. During training each slice took its volume's label; at inference, probabilities were averaged from slice to scan to unit.

#### Methods S4. Keratoconus models developed on ANTERION scans

The 452 Dresden ANTERION eyes were split once by patient, stratified by label (seed 42), into training (271 eyes, 179 keratoconus), validation (68 eyes, 45 keratoconus) and test (113 eyes, 75 keratoconus) sets. Each encoder was fine-tuned with the benchmark recipe (30 epochs, at least 600 steps; validation scored up to eight B-scans per eye; early stopping on validation AUROC with patience 10) with five seeds, and a linear probe was fitted with the L2 penalty chosen on the ANTERION validation set. Every B-scan was scored and probabilities were averaged per eye. Models were tested on the ANTERION test split (internal) and, without further training, on all 2,637 MS-39 eyes of the Moorfields keratoconus cohort (external) and on its 775-eye test split (secondary, the same eyes on which MS-39-developed models were tested). Thresholds were chosen by Youden's index on the ANTERION validation set. Paired comparisons used 2,000 patient-level bootstrap resamples. ANTERION eyes contributed about 65 B-scans each and MS-39 volumes about 12; keratoconus prevalence was 66% and 75%.

#### Methods S5. Statistical analysis

Paired differences used the bootstrap resamples described in the main Methods, with Holm correction within each task × input × evaluation set (Table S7).[4] Thresholds were chosen by Youden's index on the validation set and applied unchanged to test and external sets. Calibration was assessed with the Brier score and the 10-bin expected calibration error. The five-seed ensemble AUROC is the primary estimate; the five-seed mean ± SD reported alongside it is the mean and spread of the five individual models' AUROCs and describes training variability.

#### Methods S6. Fairness analysis

Sex and ethnicity were obtained from Moorfields Eye Hospital patient records and linked to test-set eyes by pseudonymous patient key; they were not used for pretraining or model training. Ethnicity was grouped as White, Asian or Asian British, Black or Black British, mixed or other, and not recorded; missing and 'not stated' entries were kept as their own group rather than dropped. Age was age at examination, in bands fixed per population: keratoconus diagnosis <25, 25 to 34 and ≥35 years; oculomics <60, 60 to 74 and ≥75 years. External datasets could not be linked to demographics, and keratitis test sets were too small for any subgroup to be estimable.

Subgroup AUROC was computed for the five-seed ensemble at 100% labels, with 95% CIs from 2,000 patient-level cluster bootstrap resamples; a subgroup was estimable only with at least 10 positive and 10 negative units. Sensitivity and specificity used each model's validation Youden threshold. For each attribute, the AUROC gap was the largest minus the smallest subgroup AUROC among estimable groups; because it is a maximum over groups, its bootstrap CI is biased upwards for small groups and should be read as conservative. Equalised-odds gaps were the largest differences in sensitivity and in specificity between groups. The gap of each KERAFound encoder was compared with that of each generic encoder on the same resamples (95% CI of the difference) when the same groups were estimable. These comparisons were not corrected for multiplicity and are descriptive. Oculomics controls were matched for age, so age-band AUROCs there measure performance within an age band rather than confounding by age.

#### Methods S7. Saliency maps

Grad-CAM[5] maps were computed on the final-block patch tokens of the fine-tuned models (100% of training labels, seed 0): channel weights were the mean gradient of the positive-class logit relative to the negative class, and the map was the rectified weighted sum over the $14 \times 14$ patch grid, upsampled to $224 \times 224$ pixels. Maps are shown for the six most confident true-positive test images of each task and input, selected with KERAFound-DINOv3, for KERAFound-DINOv3 and generic DINOv3 (Figure S2).

#### Results S1. Linear probing

With linear probing on frozen features (Methods S3), the ordering of encoders was the same as with fine-tuning: both KERAFound models outperformed their generic counterparts in at least 8 of the 9 AS-OCT and Placido task–input combinations, but did not differ consistently from each other (KERAFound-DINOv3 higher in 4 of 9) (Table S5 and Figure S1). For bacterial versus Acanthamoeba keratitis, linear-probe AUROCs of the four encoders ranged only from 0.836 to 0.861. For keratoconus models developed on ANTERION scans and applied to MS-39 scans, KERAFound-DINOv3 transferred best with frozen features (AUROC, 0.887, versus 0.784 for generic DINOv3 and 0.766 for ImageNet MAE), whereas KERAFound-MAE did not (0.635) (Table S6).

#### Results S2. Fairness

Ethnicity was recorded for 42% to 64% of internal test eyes (Table S9). For keratoconus diagnosis, AUROC differed little between subgroups (largest gap for KERAFound-DINOv3, 0.043, by ethnicity; Figure S3). In the oculomics tasks, disease prevalence differed by ethnicity. KERAFound-DINOv3 had a sensitivity for diabetes detection from AS-OCT of 0.87 and 0.97 but a specificity of 0.26 and 0.27 in Asian and Black patients, against 0.49 and 0.81 in White patients, and within-group AUROC ranged from 0.567 in Asian to 0.734 in Black patients. All encoders showed this pattern. Across 60 comparisons, the subgroup gaps of KERAFound encoders were similar to those of generic encoders (all 95% CIs of the difference included zero).

#### Results S3. Explainability

Grad-CAM maps of KERAFound-DINOv3 concentrated on the central cornea on AS-OCT and on the inferior Placido rings, whereas generic DINOv3 maps were more diffuse and often fell on the anterior chamber or iris (Figure S2).

### Table S1. TRIPOD+AI Checklist

| Section | Item | Checklist item | Where reported |
|---|---|---|---|
| Title | 1 | Identify the study as developing or evaluating a prediction model, the target population and the outcome | Title page |
| Abstract | 2 | See TRIPOD+AI for Abstracts checklist | Abstract |
| Introduction | 3a | Explain the health-care context and rationale for developing or evaluating the model, including references to existing models | Introduction, paragraphs 1–2 |
| | 3b | Describe the target population and the intended purpose of the model in the care pathway, including its intended users | Introduction, paragraph 3; Discussion, paragraphs 3–4 |
| | 3c | Describe any known health inequalities between sociodemographic groups | Results S2; Discussion; Table S9 |
| | 4 | Specify the study objectives, including whether the study describes development or validation of the model | Introduction, paragraph 3 |
| Methods: data | 5a | Describe the sources of data separately for development and evaluation datasets, the rationale and representativeness | Methods (Study design; Pretraining data; External evaluation); Table 1; Table S3; Methods S4; Discussion, paragraph 7 |
| | 5b | Specify the dates of the collected participant data | CADMUS December 2019 to September 2024 |
| Participants | 6a | Specify key elements of the study setting, including number and location of centres | Methods (Study design; Pretraining data) |
| | 6b | Describe the eligibility criteria for study participants | Methods (Downstream tasks); Table S3 |
| | 6c | Give details of any treatments received, if relevant | Progression: no censoring at cross-linking (Methods S2) |
| Data preparation | 7 | Describe any data pre-processing and quality checking | Methods (Pretraining data); Methods S3; Table S3 (angle readability) |
| Outcome | 8a | Clearly define the outcome, including the time horizon and how and when assessed | Methods (Downstream tasks); Table 1; Table S3 |
| | 8b | If outcome assessment requires subjective interpretation, describe the qualifications and demographics of the assessors | Labels from coded records or measurements |
| | 8c | Report any actions to blind assessment of the outcome | Labels derived from records independent of model outputs |
| Predictors | 9a | Describe the choice of initial predictors and any pre-selection | Images only |
| | 9b | Clearly define all predictors, including how and when they were measured | Methods (Pretraining data; Adaptation); Methods S2–S3 |
| | 9c | If predictor measurement requires subjective interpretation, describe assessors | Not applicable (automated images) |
| Sample size | 10 | Explain how the study size was arrived at | All eligible data; no formal calculation; minimum of five positive patients per label fraction |
| Missing data | 11 | Describe how missing data were handled | Complete-case: scans without images or labels excluded (Methods S2) |
| Analytical methods | 12a | Describe how the data were used in the analysis, including partitioning | Methods (Downstream tasks; Adaptation); Methods S4 |
| | 12b | Depending on the type of model, describe how predictors were handled | Methods (Pretraining data); Methods S3 |
| | 12c | Specify the type of model, rationale, model-building steps and hyperparameter tuning | Methods (KERAFound models, Adaptation); Table S2; Methods S3 |
| | 12d | Describe if and how any heterogeneity in estimates across clusters was handled | Patient-level cluster bootstrap; external sites analysed separately |

| Section | Item | Checklist item | Where reported |
|---|---|---|---|
| | 12e | Specify all measures and plots used to evaluate model performance | Methods (Statistical analysis); Methods S5 |
| | 12f | Describe any model updating arising from the model evaluation | Not applicable (no model updating) |
| | 12g | For model evaluation, describe how the model predictions were calculated | Methods (Adaptation); Methods S3, S5; Data and Code Sharing |
| Class imbalance | 13 | If class imbalance methods were used, state why and how | None; matched designs; prevalence reported with AUPRC (Tables S4–S6) |
| Fairness | 14 | Describe any approaches used to address model fairness and their rationale | Subgroup analysis by sex, ethnicity and age (Methods S6; Table S9; Fig. S3) |
| Model output | 15 | Specify the output of the prediction model and the rationale for any classification thresholds | Probability; Youden threshold from validation set |
| Training vs evaluation | 16 | Identify any differences between development and evaluation data in setting, eligibility, outcome and predictors | Methods (External evaluation); Methods S4; Table S3; Discussion, paragraph 5 |
| Ethical approval | 17 | Name the institutional research board or ethics committee and describe consent | Methods (Study design) |
| Open science | 18a | Give the source of funding and the role of the funders | Funding statement |
| | 18b | Declare any conflicts of interest and financial disclosures | Disclosures |
| | 18c | Indicate where the study protocol can be accessed or state that a protocol was not prepared | Protocol not prepared |
| | 18d | Provide registration information or state that the study was not registered | Not registered |
| | 18e | Provide details of the availability of the study data | Data and Code Sharing |
| | 18f | Provide details of the availability of the analytical code | Data and Code Sharing |
| Patient and public involvement | 19 | Provide details of any patient and public involvement during the design, conduct, reporting or dissemination | Methods (Study design) |
| Results: participants | 20a | Describe the flow of participants through the study | Table 1; Table S3; Methods S2 |
| | 20b | Report the characteristics overall and for each data source, including key dates, predictors and outcomes | Table 1; Table S3; Table S9; Methods (Study design) |
| | 20c | For model evaluation, show a comparison with the development data of important predictors | Table 1 (age, device, prevalence) |
| Model development | 21 | Specify the number of participants and outcome events in each analysis | Table 1; Tables S4–S6 |
| Model specification | 22 | Provide details of the full prediction model to allow predictions for new individuals | Methods; Table S2; weights and code at https://github.com/R2Squared/KERAFound |
| Model performance | 23a | Report model performance estimates with confidence intervals, including for key subgroups | Figs. 2–4 and S3; Tables S4–S9 |
| | 23b | If examined, report results of any heterogeneity in model performance across clusters | External datasets (Fig. 3; Table S6) |
| Model updating | 24 | Report the results from any model updating | Not applicable (no model updating) |
| Discussion: interpretation | 25 | Give an overall interpretation of the main results, including fairness in the context of objectives and previous studies | Discussion, paragraphs 1–6 (fairness: paragraphs 4 and 6) |
| Limitations | 26 | Discuss any limitations (such as a non-representative sample, sample size, overfitting, missing data) and their effects | Discussion, paragraph 7 |
| Usability | 27a | Describe how poor-quality or unavailable input data should be assessed and handled when implementing the model | Discussion, paragraph 5 (device shift and local calibration) |

| Section | Item | Checklist item | Where reported |
| --- | --- | --- | --- |
| | 27b | Specify whether users will be required to interact in the handling of the input data or use of the model, and what expertise is needed | Intended user and workflow |
| | 27c | Discuss any next steps for future research, with a specific view to applicability and generalisability | Discussion, paragraphs 4 and 7 |

Collins GS, et al. BMJ 2024;385:e078378. Fig. denotes figure in the main text; S denotes the Supplementary Appendix.

### Table S2. Pretraining Configuration

| Setting | KERAFound-DINOv3, AS-OCT and Placido | KERAFound-MAE, AS-OCT and Placido |
| --- | --- | --- |
| Initial weights | DINOv3 ViT-L/16, LVD-1689M | MAE ViT-L/16, ImageNet-1k |
| Code | facebookresearch/dinov3 (commit 6876159) | rmaphoh/RETFound |
| Training images | 1,243,211 (AS-OCT); 720,597 (Placido) | 1,243,211 (AS-OCT); 720,597 (Placido) |
| Length of training | 100 epochs | 800 epochs |
| Global batch size | 512 (32 per GPU × 16 GPUs) | 6,144 AS-OCT; 5,632 Placido (768 and 704 per GPU × 8 GPUs) |
| Base learning rate and schedule | $1×10^{-3}$, square-root scaling to batch size (relative to 1,024); 10 warm-up epochs, cosine decay to $1×10^{-6}$; weight decay 0.04 to 0.4; layer-wise decay 0.9 | $1.5×10^{-4}$ base (absolute $3.6×10^{-3}$ AS-OCT, $3.3×10^{-3}$ Placido); 40 warm-up epochs, cosine decay; weight decay 0.05 |
| Mask ratio / crops | Global and local crops | mask ratio 0.75 |
| Input size | 224 × 224 | 224 × 224 |
| Hardware | 16 × A100 GPUs | 16 × A100 GPUs |

### Table S3. Downstream Task Definitions

| Task | Cohort and inclusion | Label definition | Unit; split | Eyes (positive), train/val/test |
| --- | --- | --- | --- | --- |
| Keratoconus diagnosis | Keratoconus-clinic patients, Moorfields, MS-39. Keratoconus: coded diagnosis. Normal: no keratoconus; referred to keratoconus clinic and then discharged. All patients had at least one early keratoconus-clinic appointment. | Keratoconus vs. normal (patient-level diagnosis) | Eye; 55/15/30 by matched set | AS-OCT 1,463 (1,101)/399 (297)/775 (583); Placido 1,380 (1,049)/381 (292)/736 (562) |
| Keratoconus progression | New keratoconus referrals; baseline scan; ≥1 later scan; non-progressors ≥24 months' follow-up[6] | Progression: change beyond 95% precision limits adapted to disease severity, in the mean of three measures, for at least two of anterior curvature, posterior curvature and thickness (global consensus criteria; anterior radii converted with $D = 337.5/r$ and posterior radii with $D = -40/r$)[6,7] | Eye; 55/15/30 stratified | AS-OCT 883 (279)/243 (76)/496 (164); Placido 764 (238)/205 (66)/395 (122) |
| Bacterial vs. Acanthamoeba keratitis | Moorfields, MS-39; one eye-visit per eye during active infection. Bacterial or acanthamoeba: positive bacterial culture or polymerase chain reaction. 291 eyes of 280 patients | Acanthamoeba vs. bacterial | Eye; 5-fold patient-level cross-validation (train:validation 55:15 within folds) | 291 (130), each eye tested once |

| Task | Cohort and inclusion | Label definition | Unit; split | Eyes (positive), train/val/test |
| --- | --- | --- | --- | --- |
| Angle closure (AOU) | Glaucoma Service, AOU Maggiore della Carità, Novara; ANTERION Metrics protocol (six radial 16.5-mm B-scans); angle closure on gonioscopy by two consultants (iridotrabecular contact ≥180° and/or peripheral anterior synechiae) in 258 of 1,238 eyes of 628 patients (age 67.1 ± 14.0 years); 3,773 of 7,643 B-scans readable; eyes with 1° to 179° contact excluded, leaving 454 eyes of 256 patients | Iridotrabecular contact ≥180° and/or PAS vs. 0° | Eye; 55/15/30 | 246 (44)/68 (11)/140 (26) |
| Diabetes / hypertension / dyslipidaemia | First eligible exam after a recorded diagnosis of diabetes, hypertension or dyslipidaemia; controls without any of these conditions, matched 1:1 on age (±2 years) and corneal-diagnosis status | Recorded diagnosis vs. control | Eye; shared 55/15/30 | Diabetes 2,498/611/1,396; hypertension 2,437/634/1,450; dyslipidaemia 833/165/474 (about 50% positive) |
| Keratoconus, Dresden (development) | Carl Gustav Carus University Hospital, TU Dresden, Germany; ANTERION DICOM; one eye per patient; keratoconus by clinician diagnosis (452 eyes, 299 with keratoconus) | Keratoconus vs. healthy | Eye; 60/15/25 stratified (seed 42) | 271 (179)/68 (45)/113 (75) |

### Table S4. Internal Test Performance, Fine-Tuning (100% of Training Labels)

| Task | Input | Encoder | Test units (positive) | AUROC, ensemble (95% CI) | AUROC, 5 seeds mean ± SD | AUPRC (95% CI) | Sensitivity (95% CI) | Specificity (95% CI) | Brier | ECE |
| --- | --- | --- | --- | --- | --- | --- | --- | --- | --- | --- |
| Keratoconus diagnosis | AS-OCT | KERAFound-DINOv3 | 775 (583) | 0.976 (0.964–0.986) | 0.974 ± 0.001 | 0.993 (0.989–0.996) | 0.947 (0.926–0.967) | 0.870 (0.804–0.928) | 0.061 | 0.090 |
| Keratoconus diagnosis | AS-OCT | KERAFound-MAE | 775 (583) | 0.979 (0.968–0.989) | 0.978 ± 0.001 | 0.994 (0.990–0.997) | 0.940 (0.918–0.962) | 0.943 (0.902–0.977) | 0.054 | 0.089 |
| Keratoconus diagnosis | AS-OCT | DINOv3 (LVD-1689M) | 775 (583) | 0.970 (0.958–0.981) | 0.970 ± 0.002 | 0.991 (0.987–0.995) | 0.913 (0.888–0.938) | 0.943 (0.902–0.977) | 0.071 | 0.098 |
| Keratoconus diagnosis | AS-OCT | MAE (ImageNet) | 775 (583) | 0.976 (0.965–0.985) | 0.975 ± 0.001 | 0.993 (0.989–0.996) | 0.940 (0.919–0.962) | 0.927 (0.880–0.970) | 0.069 | 0.118 |
| Keratoconus diagnosis | Placido | KERAFound-DINOv3 | 736 (562) | 0.982 (0.970–0.992) | 0.980 ± 0.002 | 0.995 (0.992–0.998) | 0.929 (0.908–0.951) | 0.989 (0.964–1.000) | 0.043 | 0.066 |
| Keratoconus diagnosis | Placido | KERAFound-MAE | 736 (562) | 0.975 (0.962–0.987) | 0.973 ± 0.003 | 0.993 (0.989–0.996) | 0.884 (0.858–0.910) | 0.971 (0.942–0.995) | 0.058 | 0.071 |
| Keratoconus diagnosis | Placido | DINOv3 (LVD-1689M) | 736 (562) | 0.972 (0.958–0.984) | 0.972 ± 0.003 | 0.992 (0.988–0.996) | 0.907 (0.881–0.930) | 0.971 (0.945–0.994) | 0.055 | 0.059 |
| Keratoconus diagnosis | Placido | MAE (ImageNet) | 736 (562) | 0.973 (0.961–0.984) | 0.972 ± 0.003 | 0.992 (0.988–0.996) | 0.922 (0.898–0.943) | 0.943 (0.901–0.975) | 0.060 | 0.081 |
| Keratoconus progression | AS-OCT | KERAFound-DINOv3 | 496 (164) | 0.804 (0.742–0.851) | 0.791 ± 0.013 | 0.636 (0.539–0.737) | 0.683 (0.608–0.749) | 0.729 (0.679–0.774) | 0.177 | 0.027 |
| Keratoconus progression | AS-OCT | KERAFound-MAE | 496 (164) | 0.787 (0.732–0.832) | 0.783 ± 0.004 | 0.601 (0.514–0.690) | 0.677 (0.602–0.744) | 0.723 (0.673–0.768) | 0.178 | 0.058 |
| Keratoconus progression | AS-OCT | DINOv3 (LVD-1689M) | 496 (164) | 0.754 (0.702–0.792) | 0.749 ± 0.005 | 0.586 (0.503–0.667) | 0.683 (0.608–0.749) | 0.681 (0.629–0.729) | 0.191 | 0.065 |
| Keratoconus progression | AS-OCT | MAE (ImageNet) | 496 (164) | 0.743 (0.701–0.781) | 0.737 ± 0.011 | 0.575 (0.506–0.643) | 0.665 (0.590–0.733) | 0.675 (0.623–0.723) | 0.184 | 0.049 |
| Keratoconus progression | Placido | KERAFound-DINOv3 | 395 (122) | 0.779 (0.732–0.813) | 0.779 ± 0.008 | 0.544 (0.446–0.648) | 0.762 (0.679–0.829) | 0.645 (0.587–0.699) | 0.183 | 0.060 |

| Task | Input | Encoder | Test units (positive) | AUROC, ensemble (95% CI) | AUROC, 5 seeds mean ± SD | AUPRC (95% CI) | Sensitivity (95% CI) | Specificity (95% CI) | Brier | ECE |
|---|---|---|---|---|---|---|---|---|---|---|
| Keratoconus progression | Placido | KERAFound-MAE | 395 (122) | 0.771 (0.714–0.824) | 0.766 ± 0.008 | 0.521 (0.425–0.625) | 0.705 (0.619–0.779) | 0.733 (0.678–0.782) | 0.186 | 0.056 |
| Keratoconus progression | Placido | DINOv3 (LVD-1689M) | 395 (122) | 0.732 (0.693–0.771) | 0.728 ± 0.005 | 0.539 (0.447–0.650) | 0.615 (0.526–0.697) | 0.722 (0.666–0.772) | 0.186 | 0.103 |
| Keratoconus progression | Placido | MAE (ImageNet) | 395 (122) | 0.746 (0.683–0.802) | 0.742 ± 0.003 | 0.537 (0.439–0.643) | 0.697 (0.610–0.772) | 0.652 (0.594–0.706) | 0.187 | 0.080 |
| Bacterial vs. Acanthamoeba keratitis | AS-OCT | KERAFound-DINOv3 | 291 (130) | 0.855 (0.808–0.899) | 0.846 ± 0.006 | 0.821 (0.750–0.887) | 0.815 (0.753–0.878) | 0.814 (0.751–0.874) | 0.145 | 0.065 |
| Bacterial vs. Acanthamoeba keratitis | AS-OCT | KERAFound-MAE | 291 (130) | 0.872 (0.827–0.913) | 0.864 ± 0.007 | 0.821 (0.742–0.889) | 0.823 (0.758–0.880) | 0.839 (0.782–0.890) | 0.141 | 0.087 |
| Bacterial vs. Acanthamoeba keratitis | AS-OCT | DINOv3 (LVD-1689M) | 291 (130) | 0.810 (0.758–0.859) | 0.801 ± 0.009 | 0.772 (0.695–0.841) | 0.715 (0.632–0.788) | 0.807 (0.742–0.865) | 0.181 | 0.075 |
| Bacterial vs. Acanthamoeba keratitis | AS-OCT | MAE (ImageNet) | 291 (130) | 0.824 (0.776–0.871) | 0.813 ± 0.011 | 0.769 (0.685–0.845) | 0.731 (0.653–0.807) | 0.789 (0.726–0.854) | 0.169 | 0.059 |
| Angle closure (AOU) | AS-OCT angle | KERAFound-DINOv3 | 140 (26) | 0.914 (0.834–0.973) | 0.914 ± 0.011 | 0.774 (0.531–0.914) | 0.846 (0.608–1.000) | 0.860 (0.787–0.931) | 0.086 | 0.082 |
| Angle closure (AOU) | AS-OCT angle | KERAFound-MAE | 140 (26) | 0.877 (0.767–0.955) | 0.872 ± 0.013 | 0.722 (0.467–0.882) | 0.769 (0.530–0.947) | 0.842 (0.762–0.920) | 0.094 | 0.071 |
| Angle closure (AOU) | AS-OCT angle | DINOv3 (LVD-1689M) | 140 (26) | 0.856 (0.729–0.947) | 0.856 ± 0.011 | 0.678 (0.408–0.866) | 0.692 (0.439–0.889) | 0.860 (0.772–0.930) | 0.101 | 0.093 |
| Angle closure (AOU) | AS-OCT angle | MAE (ImageNet) | 140 (26) | 0.901 (0.803–0.969) | 0.887 ± 0.048 | 0.770 (0.522–0.917) | 0.885 (0.714–1.000) | 0.675 (0.577–0.772) | 0.088 | 0.097 |
| Diabetes | AS-OCT | KERAFound-DINOv3 | 1396 (704) | 0.722 (0.688–0.757) | 0.715 ± 0.004 | 0.702 (0.654–0.753) | 0.722 (0.685–0.761) | 0.630 (0.584–0.675) | 0.213 | 0.050 |
| Diabetes | AS-OCT | KERAFound-MAE | 1396 (704) | 0.722 (0.685–0.757) | 0.714 ± 0.004 | 0.704 (0.655–0.753) | 0.757 (0.719–0.796) | 0.569 (0.523–0.617) | 0.213 | 0.033 |
| Diabetes | AS-OCT | DINOv3 (LVD-1689M) | 1396 (704) | 0.665 (0.627–0.701) | 0.648 ± 0.028 | 0.635 (0.585–0.688) | 0.510 (0.468–0.562) | 0.724 (0.682–0.766) | 0.233 | 0.056 |
| Diabetes | AS-OCT | MAE (ImageNet) | 1396 (704) | 0.673 (0.635–0.709) | 0.663 ± 0.024 | 0.648 (0.597–0.700) | 0.857 (0.825–0.890) | 0.353 (0.309–0.401) | 0.228 | 0.022 |
| Hypertension | AS-OCT | KERAFound-DINOv3 | 1450 (724) | 0.685 (0.651–0.720) | 0.674 ± 0.007 | 0.667 (0.618–0.718) | 0.543 (0.500–0.586) | 0.747 (0.708–0.788) | 0.225 | 0.034 |
| Hypertension | AS-OCT | KERAFound-MAE | 1450 (724) | 0.624 (0.586–0.662) | 0.619 ± 0.004 | 0.617 (0.568–0.673) | 0.477 (0.433–0.528) | 0.691 (0.648–0.733) | 0.240 | 0.025 |
| Hypertension | AS-OCT | DINOv3 (LVD-1689M) | 1450 (724) | 0.558 (0.520–0.595) | 0.550 ± 0.010 | 0.530 (0.483–0.581) | 0.601 (0.557–0.642) | 0.507 (0.467–0.548) | 0.250 | 0.027 |
| Hypertension | AS-OCT | MAE (ImageNet) | 1450 (724) | 0.586 (0.548–0.627) | 0.561 ± 0.025 | 0.575 (0.524–0.633) | 0.512 (0.460–0.565) | 0.620 (0.573–0.665) | 0.248 | 0.058 |
| Dyslipidaemia | AS-OCT | KERAFound-DINOv3 | 474 (232) | 0.671 (0.613–0.727) | 0.662 ± 0.014 | 0.625 (0.544–0.713) | 0.599 (0.529–0.667) | 0.665 (0.599–0.731) | 0.232 | 0.068 |
| Dyslipidaemia | AS-OCT | KERAFound-MAE | 474 (232) | 0.628 (0.566–0.689) | 0.625 ± 0.003 | 0.629 (0.544–0.714) | 0.552 (0.463–0.637) | 0.599 (0.530–0.671) | 0.238 | 0.031 |
| Dyslipidaemia | AS-OCT | DINOv3 (LVD-1689M) | 474 (232) | 0.609 (0.549–0.668) | 0.604 ± 0.019 | 0.592 (0.515–0.678) | 0.453 (0.384–0.520) | 0.736 (0.659–0.799) | 0.247 | 0.022 |
| Dyslipidaemia | AS-OCT | MAE (ImageNet) | 474 (232) | 0.602 (0.540–0.661) | 0.603 ± 0.005 | 0.587 (0.509–0.675) | 0.409 (0.342–0.482) | 0.760 (0.699–0.823) | 0.243 | 0.068 |

Ensemble = mean predicted probability of five seeds; 95% CIs from 2,000 patient-level bootstrap resamples. Sensitivity and specificity at the Youden threshold chosen on the validation set. ECE denotes expected calibration error (10 bins). The ensemble AUROC is the primary estimate; the five-seed mean ± SD is the mean and spread of the five individual models' AUROCs and describes training variability.

### Table S5. Internal Test Performance, Linear Probing (100% of Training Labels)

| Task | Input | Encoder | Test units (positive) | AUROC, ensemble (95% CI) | AUROC, 5 seeds mean ± SD | AUPRC (95% CI) | Sensitivity (95% CI) | Specificity (95% CI) | Brier | ECE |
|---|---|---|---|---|---|---|---|---|---|---|
| Keratoconus diagnosis | AS-OCT | KERAFound-DINOv3 | 775 (583) | 0.969 (0.955–0.981) | 0.969 ± 0.000 | 0.991 (0.986–0.995) | 0.863 (0.828–0.893) | 0.974 (0.943–0.998) | 0.064 | 0.038 |
| Keratoconus diagnosis | AS-OCT | KERAFound-MAE | 775 (583) | 0.979 (0.968–0.989) | 0.979 ± 0.000 | 0.994 (0.990–0.997) | 0.906 (0.878–0.931) | 1.000 (1.000–1.000) | 0.062 | 0.093 |
| Keratoconus diagnosis | AS-OCT | DINOv3 (LVD-1689M) | 775 (583) | 0.937 (0.916–0.955) | 0.937 ± 0.000 | 0.980 (0.972–0.987) | 0.760 (0.720–0.797) | 0.958 (0.925–0.988) | 0.106 | 0.094 |
| Keratoconus diagnosis | AS-OCT | MAE (ImageNet) | 775 (583) | 0.959 (0.944–0.973) | 0.959 ± 0.000 | 0.988 (0.983–0.992) | 0.873 (0.843–0.899) | 0.948 (0.903–0.986) | 0.080 | 0.074 |
| Keratoconus diagnosis | Placido | KERAFound-DINOv3 | 736 (562) | 0.969 (0.956–0.980) | 0.969 ± 0.000 | 0.991 (0.987–0.995) | 0.916 (0.890–0.939) | 0.891 (0.843–0.939) | 0.093 | 0.146 |
| Keratoconus diagnosis | Placido | KERAFound-MAE | 736 (562) | 0.956 (0.938–0.972) | 0.956 ± 0.000 | 0.987 (0.980–0.992) | 0.852 (0.820–0.883) | 0.937 (0.893–0.974) | 0.083 | 0.076 |
| Keratoconus diagnosis | Placido | DINOv3 (LVD-1689M) | 736 (562) | 0.916 (0.891–0.938) | 0.916 ± 0.000 | 0.975 (0.965–0.983) | 0.806 (0.774–0.836) | 0.902 (0.850–0.951) | 0.104 | 0.048 |
| Keratoconus diagnosis | Placido | MAE (ImageNet) | 736 (562) | 0.930 (0.907–0.950) | 0.930 ± 0.000 | 0.978 (0.969–0.986) | 0.856 (0.827–0.883) | 0.828 (0.757–0.886) | 0.095 | 0.048 |
| Keratoconus progression | AS-OCT | KERAFound-DINOv3 | 496 (164) | 0.771 (0.732–0.811) | 0.770 ± 0.000 | 0.622 (0.529–0.727) | 0.632 (0.572–0.702) | 0.751 (0.717–0.795) | 0.177 | 0.034 |
| Keratoconus progression | AS-OCT | KERAFound-MAE | 496 (164) | 0.763 (0.722–0.801) | 0.762 ± 0.000 | 0.611 (0.514–0.690) | 0.684 (0.598–0.770) | 0.702 (0.646–0.744) | 0.179 | 0.062 |
| Keratoconus progression | AS-OCT | DINOv3 (LVD-1689M) | 496 (164) | 0.719 (0.681–0.749) | 0.719 ± 0.000 | 0.576 (0.503–0.667) | 0.695 (0.621–0.761) | 0.591 (0.549–0.631) | 0.189 | 0.061 |
| Keratoconus progression | AS-OCT | MAE (ImageNet) | 496 (164) | 0.731 (0.693–0.779) | 0.731 ± 0.000 | 0.554 (0.506–0.603) | 0.696 (0.588–0.790) | 0.610 (0.570–0.682) | 0.182 | 0.041 |
| Keratoconus progression | Placido | KERAFound-DINOv3 | 395 (122) | 0.782 (0.734–0.837) | 0.781 ± 0.000 | 0.552 (0.446–0.648) | 0.691 (0.613–0.777) | 0.680 (0.624–0.734) | 0.176 | 0.058 |
| Keratoconus progression | Placido | KERAFound-MAE | 395 (122) | 0.762 (0.725–0.808) | 0.761 ± 0.000 | 0.532 (0.425–0.625) | 0.721 (0.653–0.805) | 0.633 (0.589–0.723) | 0.179 | 0.059 |
| Keratoconus progression | Placido | DINOv3 (LVD-1689M) | 395 (122) | 0.721 (0.689–0.768) | 0.721 ± 0.000 | 0.529 (0.447–0.650) | 0.633 (0.573–0.687) | 0.633 (0.595–0.665) | 0.181 | 0.110 |
| Keratoconus progression | Placido | MAE (ImageNet) | 395 (122) | 0.741 (0.699–0.791) | 0.742 ± 0.000 | 0.539 (0.479–0.593) | 0.637 (0.549–0.723) | 0.675 (0.587–0.745) | 0.183 | 0.091 |
| Bacterial vs. Acanthamoeba keratitis | AS-OCT | KERAFound-DINOv3 | 291 (130) | 0.843 (0.795–0.888) | 0.843 ± 0.000 | 0.774 (0.691–0.856) | 0.900 (0.849–0.952) | 0.758 (0.688–0.827) | 0.161 | 0.139 |
| Bacterial vs. Acanthamoeba keratitis | AS-OCT | KERAFound-MAE | 291 (130) | 0.861 (0.813–0.905) | 0.861 ± 0.000 | 0.811 (0.731–0.887) | 0.831 (0.763–0.897) | 0.770 (0.710–0.831) | 0.142 | 0.094 |

| Task | Input | Encoder | Test units (positive) | AUROC, ensemble (95% CI) | AUROC, 5 seeds mean ± SD | AUPRC (95% CI) | Sensitivity (95% CI) | Specificity (95% CI) | Brier | ECE |
|---|---|---|---|---|---|---|---|---|---|---|
| Bacterial vs. Acanthamoeba keratitis | AS-OCT | DINOv3 (LVD-1689M) | 291 (130) | 0.847 (0.799–0.889) | 0.847 ± 0.000 | 0.805 (0.731–0.868) | 0.762 (0.688–0.827) | 0.789 (0.726–0.861) | 0.158 | 0.080 |
| Bacterial vs. Acanthamoeba keratitis | AS-OCT | MAE (ImageNet) | 291 (130) | 0.836 (0.789–0.881) | 0.836 ± 0.000 | 0.785 (0.707–0.860) | 0.831 (0.767–0.893) | 0.714 (0.646–0.780) | 0.164 | 0.065 |
| Angle closure (AOU) | AS-OCT angle | KERAFound-DINOv3 | 140 (26) | 0.889 (0.783–0.963) | 0.889 ± 0.000 | 0.769 (0.537–0.907) | 0.885 (0.750–1.000) | 0.711 (0.609–0.808) | 0.083 | 0.038 |
| Angle closure (AOU) | AS-OCT angle | KERAFound-MAE | 140 (26) | 0.861 (0.736–0.950) | 0.861 ± 0.000 | 0.662 (0.395–0.899) | 0.923 (0.800–1.000) | 0.500 (0.401–0.603) | 0.090 | 0.057 |
| Angle closure (AOU) | AS-OCT angle | DINOv3 (LVD-1689M) | 140 (26) | 0.845 (0.720–0.934) | 0.845 ± 0.000 | 0.578 (0.342–0.835) | 0.731 (0.500–0.898) | 0.807 (0.717–0.881) | 0.109 | 0.052 |
| Angle closure (AOU) | AS-OCT angle | MAE (ImageNet) | 140 (26) | 0.877 (0.746–0.966) | 0.877 ± 0.000 | 0.727 (0.470–0.916) | 0.846 (0.608–1.000) | 0.807 (0.716–0.884) | 0.091 | 0.064 |
| Diabetes | AS-OCT | KERAFound-DINOv3 | 1396 (704) | 0.727 (0.692–0.761) | 0.727 ± 0.000 | 0.704 (0.656–0.756) | 0.445 (0.400–0.491) | 0.841 (0.808–0.872) | 0.212 | 0.031 |
| Diabetes | AS-OCT | KERAFound-MAE | 1396 (704) | 0.731 (0.697–0.765) | 0.731 ± 0.000 | 0.709 (0.661–0.757) | 0.659 (0.620–0.706) | 0.701 (0.656–0.744) | 0.211 | 0.035 |
| Diabetes | AS-OCT | DINOv3 (LVD-1689M) | 1396 (704) | 0.684 (0.649–0.719) | 0.684 ± 0.000 | 0.654 (0.604–0.706) | 0.594 (0.552–0.646) | 0.663 (0.622–0.704) | 0.224 | 0.028 |
| Diabetes | AS-OCT | MAE (ImageNet) | 1396 (704) | 0.691 (0.656–0.726) | 0.691 ± 0.000 | 0.675 (0.625–0.725) | 0.764 (0.727–0.802) | 0.507 (0.460–0.555) | 0.223 | 0.032 |
| Hypertension | AS-OCT | KERAFound-DINOv3 | 1450 (724) | 0.643 (0.606–0.680) | 0.643 ± 0.000 | 0.625 (0.577–0.676) | 0.436 (0.394–0.478) | 0.749 (0.714–0.788) | 0.235 | 0.020 |
| Hypertension | AS-OCT | KERAFound-MAE | 1450 (724) | 0.646 (0.611–0.682) | 0.646 ± 0.000 | 0.650 (0.602–0.698) | 0.620 (0.577–0.666) | 0.588 (0.545–0.633) | 0.233 | 0.019 |
| Hypertension | AS-OCT | DINOv3 (LVD-1689M) | 1450 (724) | 0.591 (0.553–0.631) | 0.591 ± 0.000 | 0.575 (0.525–0.629) | 0.546 (0.501–0.592) | 0.562 (0.519–0.611) | 0.243 | 0.019 |
| Hypertension | AS-OCT | MAE (ImageNet) | 1450 (724) | 0.589 (0.551–0.627) | 0.589 ± 0.000 | 0.581 (0.531–0.635) | 0.586 (0.540–0.631) | 0.529 (0.487–0.575) | 0.244 | 0.017 |
| Dyslipidaemia | AS-OCT | KERAFound-DINOv3 | 474 (232) | 0.655 (0.596–0.712) | 0.655 ± 0.000 | 0.621 (0.541–0.710) | 0.539 (0.464–0.619) | 0.678 (0.613–0.739) | 0.232 | 0.034 |
| Dyslipidaemia | AS-OCT | KERAFound-MAE | 474 (232) | 0.658 (0.599–0.719) | 0.658 ± 0.000 | 0.643 (0.562–0.726) | 0.591 (0.513–0.670) | 0.645 (0.575–0.712) | 0.231 | 0.028 |
| Dyslipidaemia | AS-OCT | DINOv3 (LVD-1689M) | 474 (232) | 0.628 (0.567–0.685) | 0.628 ± 0.000 | 0.611 (0.527–0.699) | 0.582 (0.506–0.657) | 0.550 (0.472–0.620) | 0.244 | 0.045 |
| Dyslipidaemia | AS-OCT | MAE (ImageNet) | 474 (232) | 0.617 (0.557–0.674) | 0.617 ± 0.000 | 0.606 (0.528–0.689) | 0.470 (0.402–0.536) | 0.653 (0.579–0.713) | 0.247 | 0.077 |

The linear probe is deterministic given the training data, so the seed SD reflects only the label subset (zero at 100% of labels).

### Table S6. External Evaluation

| External dataset | Adaptation | Encoder | Units (positive) | AUROC (95% CI) | AUPRC (95% CI) | Sensitivity (95% CI) | Specificity (95% CI) |
|---|---|---|---|---|---|---|---|
| Keratoconus, ANTERION→MS-39 (all eyes) | Fine-tuning | KERAFound-DINOv3 | 2,637 (1,981) | 0.935 (0.924–0.944) | 0.980 (0.976–0.984) | 0.739 (0.718–0.760) | 0.992 (0.985–0.999) |
| Keratoconus, ANTERION→MS-39 (all eyes) | Fine-tuning | KERAFound-MAE | 2,637 (1,981) | 0.939 (0.929–0.948) | 0.980 (0.976–0.984) | 1.000 (1.000–1.000) | 0.000 (0.000–0.000) |

| External dataset | Adaptation | Encoder | Units (positive) | AUROC (95% CI) | AUPRC (95% CI) | Sensitivity (95% CI) | Specificity (95% CI) |
|---|---|---|---|---|---|---|---|
| Keratoconus, ANTERION→MS-39 (all eyes) | Fine-tuning | DINOv3 (LVD-1689M) | 2,637 (1,981) | 0.750 (0.720–0.778) | 0.888 (0.866–0.907) | 0.826 (0.808–0.844) | 0.538 (0.489–0.586) |
| Keratoconus, ANTERION→MS-39 (all eyes) | Fine-tuning | MAE (ImageNet) | 2,637 (1,981) | 0.924 (0.911–0.936) | 0.975 (0.969–0.979) | 0.935 (0.923–0.946) | 0.625 (0.575–0.674) |
| Keratoconus, ANTERION→MS-39 (all eyes) | Linear probe | KERAFound-DINOv3 | 2,637 (1,981) | 0.887 (0.870–0.904) | 0.960 (0.951–0.968) | 0.276 (0.255–0.299) | 0.995 (0.990–1.000) |
| Keratoconus, ANTERION→MS-39 (all eyes) | Linear probe | KERAFound-MAE | 2,637 (1,981) | 0.635 (0.598–0.669) | 0.809 (0.778–0.838) | 0.090 (0.075–0.107) | 0.918 (0.890–0.944) |
| Keratoconus, ANTERION→MS-39 (all eyes) | Linear probe | DINOv3 (LVD-1689M) | 2,637 (1,981) | 0.784 (0.758–0.809) | 0.909 (0.892–0.925) | 0.988 (0.982–0.993) | 0.108 (0.080–0.137) |
| Keratoconus, ANTERION→MS-39 (all eyes) | Linear probe | MAE (ImageNet) | 2,637 (1,981) | 0.766 (0.739–0.791) | 0.904 (0.887–0.919) | 0.008 (0.004–0.013) | 1.000 (1.000–1.000) |

Models were applied without retraining. Keratoconus models were developed on 271 Dresden ANTERION training eyes and applied to all 2,637 Moorfields MS-39 eyes. Thresholds were chosen on the corresponding validation set. Results on the ANTERION internal test set and the MS-39 test split are in Table S8.

### Table S7. Prespecified Paired Comparisons of AUROC

| Protocol | Task | Input | Evaluation set | Comparison | ΔAUROC (95% CI) | P (primary outcome only) |
|---|---|---|---|---|---|---|
| FT | Keratoconus diagnosis | AS-OCT | Internal test | KF-DINOv3 − DINOv3 (LVD) | +0.005 (−0.003 to +0.014) | 0.581 |
| FT | Keratoconus diagnosis | AS-OCT | Internal test | KF-MAE − MAE (ImageNet) | +0.003 (−0.003 to +0.009) | 0.681 |
| FT | Keratoconus diagnosis | AS-OCT | Internal test | KF-DINOv3 − KF-MAE | −0.003 (−0.008 to +0.000) | 0.318 |
| FT | Keratoconus diagnosis | Placido | Internal test | KF-DINOv3 − DINOv3 (LVD) | +0.010 (+0.003 to +0.018) | 0.028 |
| FT | Keratoconus diagnosis | Placido | Internal test | KF-MAE − MAE (ImageNet) | +0.002 (−0.006 to +0.010) | 0.647 |
| FT | Keratoconus diagnosis | Placido | Internal test | KF-DINOv3 − KF-MAE | +0.007 (+0.001 to +0.014) | 0.039 |
| FT | Keratoconus progression | AS-OCT | Internal test | KF-DINOv3 − DINOv3 (LVD) | +0.050 (+0.009 to +0.094) | 0.016 |
| FT | Keratoconus progression | AS-OCT | Internal test | KF-MAE − MAE (ImageNet) | +0.044 (−0.008 to +0.096) | 0.097 |
| FT | Keratoconus progression | AS-OCT | Internal test | KF-DINOv3 − KF-MAE | +0.017 (−0.003 to +0.037) | 0.096 |
| FT | Keratoconus progression | Placido | Internal test | KF-DINOv3 − DINOv3 (LVD) | +0.047 (+0.014 to +0.082) | 0.005 |
| FT | Keratoconus progression | Placido | Internal test | KF-MAE − MAE (ImageNet) | +0.025 (−0.005 to +0.058) | 0.1 |
| FT | Keratoconus progression | Placido | Internal test | KF-DINOv3 − KF-MAE | +0.008 (−0.002 to +0.019) | 0.12 |
| FT | Bacterial vs. Acanthamoeba keratitis | AS-OCT | Pooled cross-validation | KF-DINOv3 − DINOv3 (LVD) | +0.046 (+0.003 to +0.086) | 0.037 |
| FT | Bacterial vs. Acanthamoeba keratitis | AS-OCT | Pooled cross-validation | KF-MAE − MAE (ImageNet) | +0.048 (+0.017 to +0.079) | 0.002 |
| FT | Bacterial vs. Acanthamoeba keratitis | AS-OCT | Pooled cross-validation | KF-DINOv3 − KF-MAE | −0.017 (−0.043 to +0.008) | 0.209 |
| FT | Angle closure (AOU) | AS-OCT angle | Internal test | KF-DINOv3 − DINOv3 (LVD) | +0.059 (+0.012 to +0.125) | 0.035 |
| FT | Angle closure (AOU) | AS-OCT angle | Internal test | KF-MAE − MAE (ImageNet) | −0.024 (−0.070 to +0.018) | 0.501 |
| FT | Angle closure (AOU) | AS-OCT angle | Internal test | KF-DINOv3 − KF-MAE | +0.037 (+0.011 to +0.080) | 0.006 |
| FT | Diabetes | AS-OCT | Internal test | KF-DINOv3 − DINOv3 (LVD) | +0.057 (+0.032 to +0.082) | 0.002 |

| Protocol | Task | Input | Evaluation set | Comparison | ΔAUROC (95% CI) | P (primary outcome only) |
|---|---|---|---|---|---|---|
| FT | Diabetes | AS-OCT | Internal test | KF-MAE − MAE (ImageNet) | +0.049 (+0.021 to +0.075) | 0.005 |
| FT | Diabetes | AS-OCT | Internal test | KF-DINOv3 − KF-MAE | +0.000 (−0.021 to +0.021) | 0.978 |
| FT | Hypertension | AS-OCT | Internal test | KF-DINOv3 − DINOv3 (LVD) | +0.127 (+0.087 to +0.170) | 0.002 |
| FT | Hypertension | AS-OCT | Internal test | KF-MAE − MAE (ImageNet) | +0.038 (+0.017 to +0.059) | 0.002 |
| FT | Hypertension | AS-OCT | Internal test | KF-DINOv3 − KF-MAE | +0.061 (+0.032 to +0.092) | 0.002 |
| FT | Dyslipidaemia | AS-OCT | Internal test | KF-DINOv3 − DINOv3 (LVD) | +0.062 (+0.007 to +0.120) | 0.109 |
| FT | Dyslipidaemia | AS-OCT | Internal test | KF-MAE − MAE (ImageNet) | +0.026 (−0.018 to +0.068) | 0.227 |
| FT | Dyslipidaemia | AS-OCT | Internal test | KF-DINOv3 − KF-MAE | +0.043 (−0.005 to +0.092) | 0.165 |
| LP | Keratoconus diagnosis | AS-OCT | Internal test | KF-DINOv3 − DINOv3 (LVD) | +0.031 (+0.018 to +0.047) | – |
| LP | Keratoconus diagnosis | AS-OCT | Internal test | KF-MAE − MAE (ImageNet) | +0.020 (+0.012 to +0.029) | – |
| LP | Keratoconus diagnosis | AS-OCT | Internal test | KF-DINOv3 − KF-MAE | −0.011 (−0.018 to −0.004) | – |
| LP | Keratoconus diagnosis | Placido | Internal test | KF-DINOv3 − DINOv3 (LVD) | +0.053 (+0.035 to +0.073) | – |
| LP | Keratoconus diagnosis | Placido | Internal test | KF-MAE − MAE (ImageNet) | +0.026 (+0.010 to +0.044) | – |
| LP | Keratoconus diagnosis | Placido | Internal test | KF-DINOv3 − KF-MAE | +0.013 (+0.001 to +0.025) | – |
| LP | Keratoconus progression | AS-OCT | Internal test | KF-DINOv3 − DINOv3 (LVD) | +0.052 (+0.005 to +0.101) | – |
| LP | Keratoconus progression | AS-OCT | Internal test | KF-MAE − MAE (ImageNet) | +0.032 (−0.006 to +0.073) | – |
| LP | Keratoconus progression | AS-OCT | Internal test | KF-DINOv3 − KF-MAE | +0.008 (−0.007 to +0.024) | – |
| LP | Keratoconus progression | Placido | Internal test | KF-DINOv3 − DINOv3 (LVD) | +0.061 (+0.018 to +0.108) | – |
| LP | Keratoconus progression | Placido | Internal test | KF-MAE − MAE (ImageNet) | +0.021 (−0.004 to +0.048) | – |
| LP | Keratoconus progression | Placido | Internal test | KF-DINOv3 − KF-MAE | +0.020 (−0.004 to +0.046) | – |
| LP | Bacterial vs. Acanthamoeba keratitis | AS-OCT | Pooled cross-validation | KF-DINOv3 − DINOv3 (LVD) | −0.003 (−0.033 to +0.025) | – |
| LP | Bacterial vs. Acanthamoeba keratitis | AS-OCT | Pooled cross-validation | KF-MAE − MAE (ImageNet) | +0.025 (−0.008 to +0.058) | – |
| LP | Bacterial vs. Acanthamoeba keratitis | AS-OCT | Pooled cross-validation | KF-DINOv3 − KF-MAE | −0.018 (−0.053 to +0.015) | – |
| LP | Angle closure (AOU) | AS-OCT angle | Internal test | KF-DINOv3 − DINOv3 (LVD) | +0.044 (−0.007 to +0.106) | – |
| LP | Angle closure (AOU) | AS-OCT angle | Internal test | KF-MAE − MAE (ImageNet) | −0.016 (−0.082 to +0.039) | – |
| LP | Angle closure (AOU) | AS-OCT angle | Internal test | KF-DINOv3 − KF-MAE | +0.028 (−0.002 to +0.070) | – |
| LP | Diabetes | AS-OCT | Internal test | KF-DINOv3 − DINOv3 (LVD) | +0.043 (+0.022 to +0.063) | – |
| LP | Diabetes | AS-OCT | Internal test | KF-MAE − MAE (ImageNet) | +0.040 (+0.018 to +0.063) | – |
| LP | Diabetes | AS-OCT | Internal test | KF-DINOv3 − KF-MAE | −0.005 (−0.024 to +0.014) | – |
| LP | Hypertension | AS-OCT | Internal test | KF-DINOv3 − DINOv3 (LVD) | +0.051 (+0.028 to +0.075) | – |
| LP | Hypertension | AS-OCT | Internal test | KF-MAE − MAE (ImageNet) | +0.057 (+0.027 to +0.089) | – |
| LP | Hypertension | AS-OCT | Internal test | KF-DINOv3 − KF-MAE | −0.003 (−0.030 to +0.024) | – |
| LP | Dyslipidaemia | AS-OCT | Internal test | KF-DINOv3 − DINOv3 (LVD) | +0.027 (−0.017 to +0.074) | – |
| LP | Dyslipidaemia | AS-OCT | Internal test | KF-MAE − MAE (ImageNet) | +0.041 (−0.006 to +0.087) | – |
| LP | Dyslipidaemia | AS-OCT | Internal test | KF-DINOv3 − KF-MAE | −0.003 (−0.041 to +0.033) | – |
| FT | Keratoconus diagnosis, ANTERION-developed ‡ | AS-OCT | ANTERION internal test | KF-DINOv3 − DINOv3 (LVD) | +0.002 (−0.000 to +0.008) | – |

| Protocol | Task | Input | Evaluation set | Comparison | ΔAUROC (95% CI) | P (primary outcome only) |
| --- | --- | --- | --- | --- | --- | --- |
| FT | Keratoconus diagnosis, ANTERION-developed ‡ | AS-OCT | ANTERION internal test | KF-MAE − MAE (ImageNet) | −0.007 (−0.023 to +0.001) | – |
| FT | Keratoconus diagnosis, ANTERION-developed ‡ | AS-OCT | ANTERION internal test | KF-DINOv3 − KF-MAE | +0.004 (+0.000 to +0.010) | – |
| FT | Keratoconus diagnosis, ANTERION-developed ‡ | AS-OCT | External, MS-39 all eyes | KF-DINOv3 − DINOv3 (LVD) | +0.185 (+0.159 to +0.212) | – |
| FT | Keratoconus diagnosis, ANTERION-developed ‡ | AS-OCT | External, MS-39 all eyes | KF-MAE − MAE (ImageNet) | +0.015 (+0.007 to +0.022) | – |
| FT | Keratoconus diagnosis, ANTERION-developed ‡ | AS-OCT | External, MS-39 all eyes | KF-DINOv3 − KF-MAE | −0.004 (−0.012 to +0.005) | – |
| FT | Keratoconus diagnosis, ANTERION-developed ‡ | AS-OCT | External, MS-39 test split | KF-DINOv3 − DINOv3 (LVD) | +0.207 (+0.159 to +0.252) | – |
| FT | Keratoconus diagnosis, ANTERION-developed ‡ | AS-OCT | External, MS-39 test split | KF-MAE − MAE (ImageNet) | +0.028 (+0.014 to +0.042) | – |
| FT | Keratoconus diagnosis, ANTERION-developed ‡ | AS-OCT | External, MS-39 test split | KF-DINOv3 − KF-MAE | −0.013 (−0.030 to +0.003) | – |
| LP | Keratoconus diagnosis, ANTERION-developed ‡ | AS-OCT | ANTERION internal test | KF-DINOv3 − DINOv3 (LVD) | −0.018 (−0.039 to −0.003) | – |
| LP | Keratoconus diagnosis, ANTERION-developed ‡ | AS-OCT | ANTERION internal test | KF-MAE − MAE (ImageNet) | −0.006 (−0.023 to +0.011) | – |
| LP | Keratoconus diagnosis, ANTERION-developed ‡ | AS-OCT | ANTERION internal test | KF-DINOv3 − KF-MAE | −0.002 (−0.014 to +0.008) | – |
| LP | Keratoconus diagnosis, ANTERION-developed ‡ | AS-OCT | External, MS-39 all eyes | KF-DINOv3 − DINOv3 (LVD) | +0.103 (+0.082 to +0.126) | – |
| LP | Keratoconus diagnosis, ANTERION-developed ‡ | AS-OCT | External, MS-39 all eyes | KF-MAE − MAE (ImageNet) | −0.131 (−0.166 to −0.098) | – |
| LP | Keratoconus diagnosis, ANTERION-developed ‡ | AS-OCT | External, MS-39 all eyes | KF-DINOv3 − KF-MAE | +0.252 (+0.220 to +0.285) | – |
| LP | Keratoconus diagnosis, ANTERION-developed ‡ | AS-OCT | External, MS-39 test split | KF-DINOv3 − DINOv3 (LVD) | +0.135 (+0.090 to +0.181) | – |
| LP | Keratoconus diagnosis, ANTERION-developed ‡ | AS-OCT | External, MS-39 test split | KF-MAE − MAE (ImageNet) | −0.157 (−0.220 to −0.091) | – |
| LP | Keratoconus diagnosis, ANTERION-developed ‡ | AS-OCT | External, MS-39 test split | KF-DINOv3 − KF-MAE | +0.245 (+0.182 to +0.304) | – |

Paired differences on the same 2,000 patient-level bootstrap resamples. P values are given for the primary outcome (fine-tuning, internal test sets) only; other comparisons are reported with 95% CIs. Holm correction within each task × input × evaluation set. FT denotes fine-tuning and LP linear probing. ‡ Models developed on Dresden ANTERION scans (Methods S4).

### Table S8. Keratoconus Models Developed on ANTERION Scans

| Evaluation set | Adaptation | Encoder | Eyes (positive) | AUROC (95% CI) | AUROC, 5 seeds mean ± SD | AUPRC (95% CI) | Sensitivity (95% CI) | Specificity (95% CI) |
| --- | --- | --- | --- | --- | --- | --- | --- | --- |
| ANTERION internal test | Fine-tuning | KERAFound-DINOv3 | 113 (75) | 0.995 (0.982–1.000) | 0.994 ± 0.002 | 0.998 (0.992–1.000) | 0.987 (0.958–1.000) | 0.947 (0.867–1.000) |
| ANTERION internal test | Fine-tuning | KERAFound-MAE | 113 (75) | 0.991 (0.972–1.000) | 0.991 ± 0.002 | 0.997 (0.989–1.000) | 0.973 (0.932–1.000) | 0.974 (0.912–1.000) |

| Evaluation set | Adaptation | Encoder | Eyes (positive) | AUROC (95% CI) | AUROC, 5 seeds mean ± SD | AUPRC (95% CI) | Sensitivity (95% CI) | Specificity (95% CI) |
|---|---|---|---|---|---|---|---|---|
| ANTERION internal test | Fine-tuning | DINOv3 (LVD-1689M) | 113 (75) | 0.993 (0.976–1.000) | 0.993 ± 0.001 | 0.997 (0.990–1.000) | 0.973 (0.932–1.000) | 1.000 (1.000–1.000) |
| ANTERION internal test | Fine-tuning | MAE (ImageNet) | 113 (75) | 0.998 (0.994–1.000) | 0.998 ± 0.001 | 0.999 (0.997–1.000) | 0.973 (0.932–1.000) | 0.974 (0.912–1.000) |
| ANTERION internal test | Linear probe | KERAFound-DINOv3 | 113 (75) | 0.975 (0.950–0.994) | – | 0.989 (0.976–0.998) | 0.920 (0.851–0.974) | 0.895 (0.784–0.977) |
| ANTERION internal test | Linear probe | KERAFound-MAE | 113 (75) | 0.978 (0.954–0.996) | – | 0.990 (0.979–0.998) | 0.907 (0.833–0.969) | 0.974 (0.912–1.000) |
| ANTERION internal test | Linear probe | DINOv3 (LVD-1689M) | 113 (75) | 0.993 (0.981–0.999) | – | 0.996 (0.990–1.000) | 0.947 (0.893–0.988) | 0.921 (0.830–1.000) |
| ANTERION internal test | Linear probe | MAE (ImageNet) | 113 (75) | 0.983 (0.962–0.998) | – | 0.992 (0.982–0.999) | 0.960 (0.915–1.000) | 0.895 (0.786–0.977) |
| MS-39 test split (external) | Fine-tuning | KERAFound-DINOv3 | 775 (583) | 0.922 (0.900–0.942) | 0.920 ± 0.007 | 0.976 (0.968–0.984) | 0.710 (0.668–0.749) | 1.000 (1.000–1.000) |
| MS-39 test split (external) | Fine-tuning | KERAFound-MAE | 775 (583) | 0.935 (0.916–0.953) | 0.931 ± 0.011 | 0.979 (0.971–0.986) | 1.000 (1.000–1.000) | 0.000 (0.000–0.000) |
| MS-39 test split (external) | Fine-tuning | DINOv3 (LVD-1689M) | 775 (583) | 0.715 (0.661–0.770) | 0.718 ± 0.036 | 0.874 (0.835–0.912) | 0.813 (0.778–0.848) | 0.484 (0.399–0.575) |
| MS-39 test split (external) | Fine-tuning | MAE (ImageNet) | 775 (583) | 0.907 (0.882–0.930) | 0.901 ± 0.030 | 0.969 (0.959–0.979) | 0.921 (0.897–0.943) | 0.589 (0.505–0.679) |
| MS-39 test split (external) | Linear probe | KERAFound-DINOv3 | 775 (583) | 0.877 (0.841–0.907) | – | 0.958 (0.941–0.972) | 0.259 (0.216–0.300) | 0.995 (0.983–1.000) |
| MS-39 test split (external) | Linear probe | KERAFound-MAE | 775 (583) | 0.632 (0.573–0.696) | – | 0.821 (0.768–0.869) | 0.103 (0.070–0.138) | 0.927 (0.874–0.970) |
| MS-39 test split (external) | Linear probe | DINOv3 (LVD-1689M) | 775 (583) | 0.742 (0.691–0.792) | – | 0.888 (0.851–0.922) | 0.985 (0.971–0.995) | 0.078 (0.035–0.129) |
| MS-39 test split (external) | Linear probe | MAE (ImageNet) | 775 (583) | 0.789 (0.743–0.834) | – | 0.914 (0.886–0.940) | 0.012 (0.003–0.023) | 1.000 (1.000–1.000) |

Models developed on Dresden ANTERION scans (single 60/15/25 split; Methods S4): ANTERION internal test set and the 775-eye MS-39 test split. Results on all 2,637 MS-39 eyes are in Table S6. The linear probe is deterministic, so no seed spread is given.

### Table S9. Test-Set Demographics and Fine-Tuned Subgroup AUROC Gaps for KERAFound-DINOv3

| Task | Input | Test units | Female, % | White | Asian | Black | Mixed or other | Not recorded | AUROC gap by sex (95% CI); lowest group | AUROC gap by ethnicity (95% CI); lowest group | AUROC gap by age (95% CI); lowest group |
|---|---|---|---|---|---|---|---|---|---|---|---|
| Keratoconus diagnosis | AS-OCT | 775 | 38 | 105 | 75 | 53 | 92 | 450 | 0.002 (0.000–0.034); Female | 0.043 (0.007–0.113); White | 0.024 (0.005–0.058); ≥35 y |
| Keratoconus diagnosis | Placido | 736 | 38 | 103 | 76 | 49 | 90 | 418 | 0.002 (0.000–0.031); Female | 0.020 (0.005–0.081); White | 0.019 (0.005–0.046); ≥35 y |
| Diabetes | AS-OCT | 1,396 | 52 | 369 | 172 | 156 | 202 | 497 | 0.013 (0.001–0.086); Male | 0.167 (0.079–0.338); Asian | 0.034 (0.011–0.128); 60–74 y |
| Hypertension | AS-OCT | 1,450 | 52 | 416 | 133 | 137 | 209 | 555 | 0.035 (0.002–0.107); Male | 0.128 (0.062–0.298); Asian | 0.108 (0.052–0.209); 60–74 y |
| Dyslipidaemia | AS-OCT | 474 | 51 | 146 | 48 | 33 | 62 | 185 | 0.016 (0.002–0.140); Female | 0.163 (0.100–0.462); mixed/other | 0.064 (0.019–0.249); <60 y |

Ethnicity columns give the number of test units per group. The AUROC gap is the largest minus the smallest subgroup AUROC among subgroups with at least 10 positive and 10 negative units; its bootstrap CI is conservative (Methods S6). Age bands: keratoconus diagnosis <25, 25–34 and ≥35 years; oculomics <60, 60–74 and ≥75 years. Gaps for all four encoders are shown in Figure S3. Across 60 comparisons, all 95% CIs for the difference between the gap of a KERAFound encoder and that of a generic encoder included zero.

### Figure S1. Internal Test Performance with Fine-Tuning and Linear Probing

Panels A through I show, for each task and input, the AUROC of the five-seed ensemble with fine-tuning (wide, pale bars; grey 95% confidence intervals) and with linear probing on frozen features (narrow, solid bars; black 95% confidence intervals), both with 100% of training labels, on the same y-axis scale as Figure 2 (0.5 to 1.0). The difference between the two bars shows the gain from fine-tuning. As a secondary outcome, linear-probing results are shown with confidence intervals only. Confidence intervals are from 2,000 patient-level bootstrap resamples.

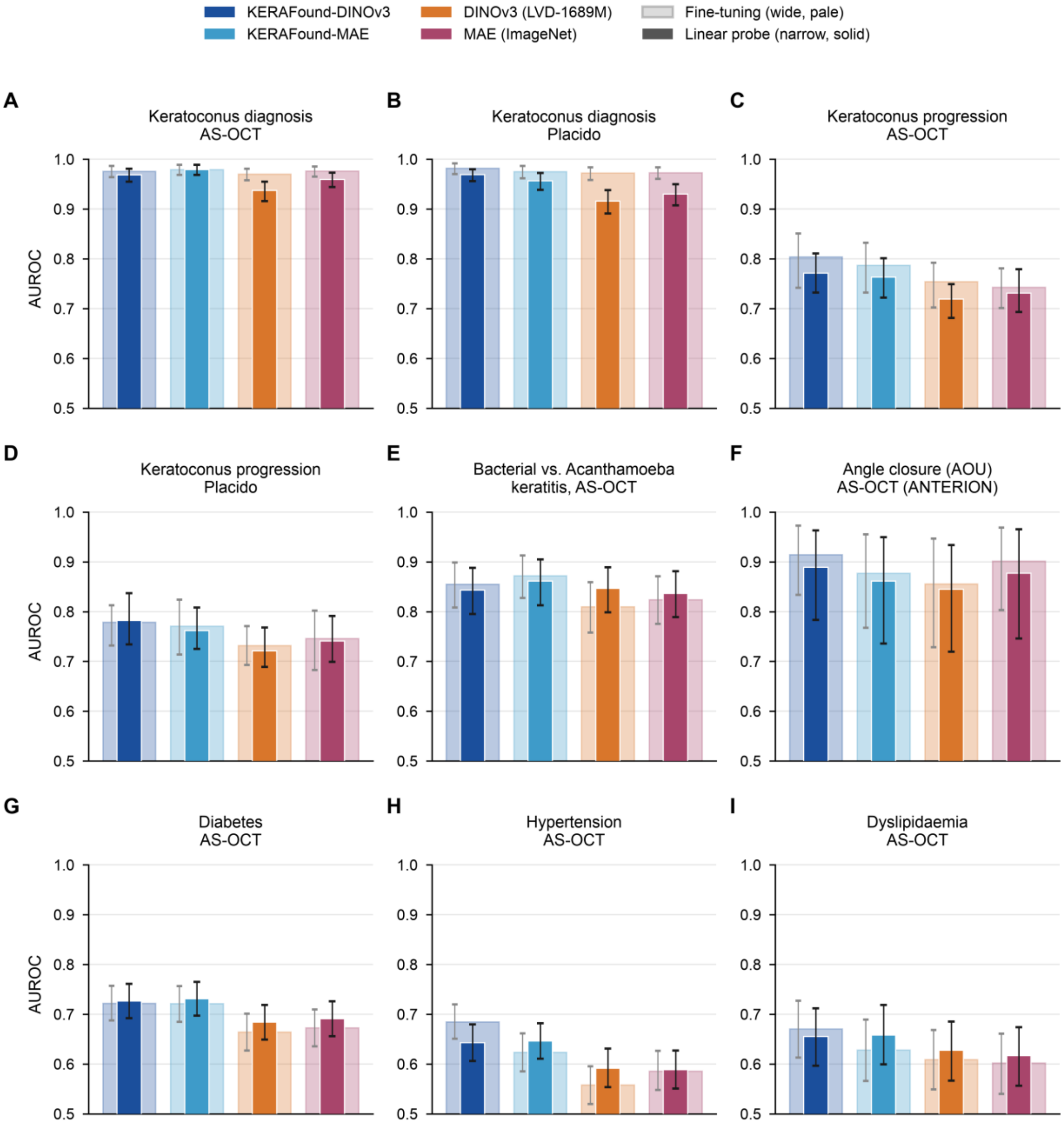

### Figure S2. Grad-CAM Saliency Maps

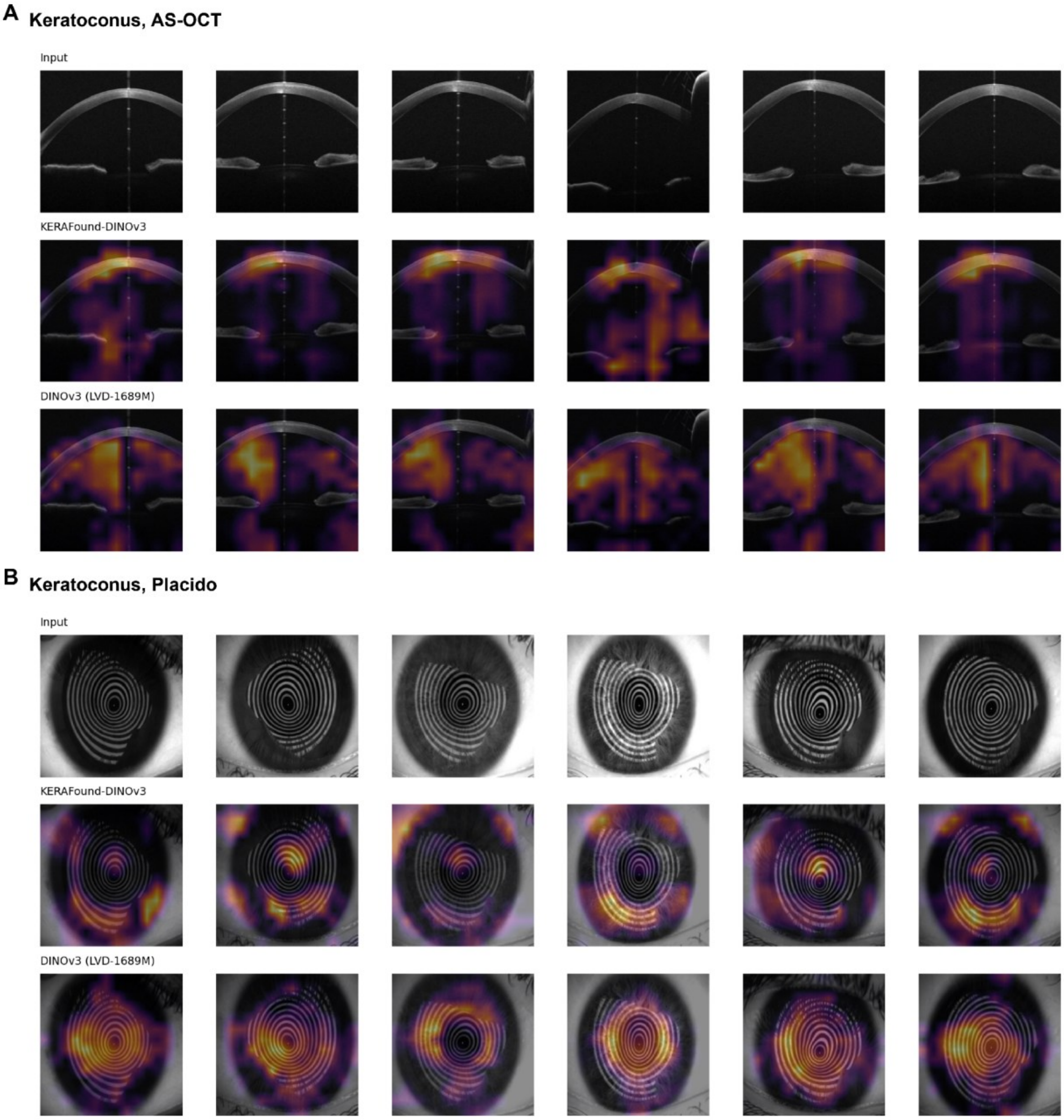


The six most confident true-positive test cases for keratoconus on AS-OCT (A) and Placido images (B), for the fine-tuned KERAFound-DINOv3 and generic DINOv3 models. Brighter colours indicate regions with greater influence on the prediction.

### Figure S3. Subgroup Performance Gaps by Sex, Ethnicity and Age

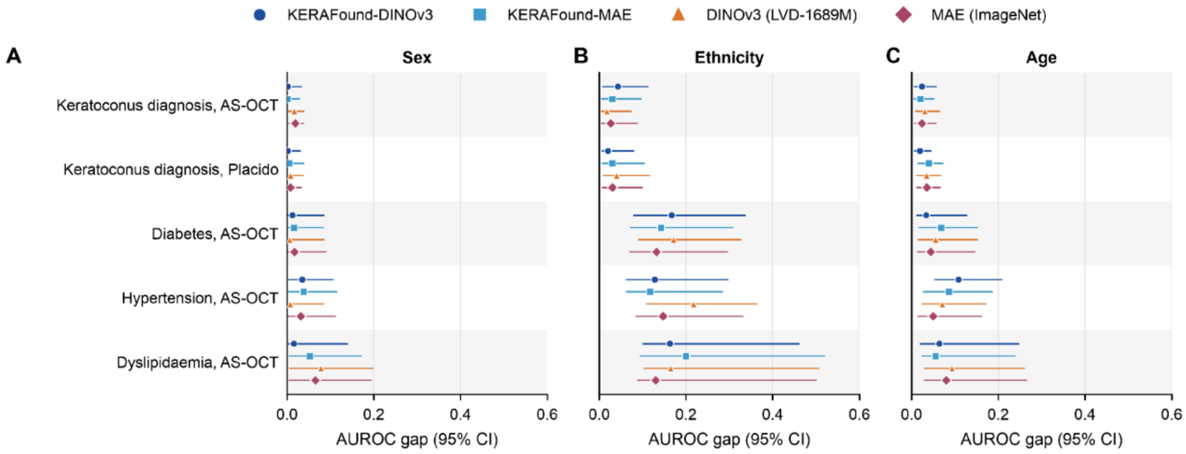


For each fine-tuned encoder, the AUROC gap is the largest minus the smallest subgroup AUROC among subgroups with at least 10 positive and 10 negative units on the internal test set (Methods S6). Error bars are 95% confidence intervals from 2,000 patient-level bootstrap resamples; because the gap is a maximum over groups, these intervals are conservative. Ethnicity groups were White, Asian, Black, mixed or other, and not recorded. Bacterial vs. Acanthamoeba keratitis was evaluated by cross-validation and is not included. Subgroup AUROCs are given in the source data.
